# OncoITE: Machine learning to predict personalized treatment outcomes in advanced non-small cell lung cancer

**DOI:** 10.64898/2026.12.14.26369855

**Authors:** Jonas Schweisthal, Octavia-Andreea Ciora, Dennis Frauen, Christoph Kurz, Oonagh Dowling, Thirupathi Pattipaka, Stefan Feuerriegel

## Abstract

Advanced non-small cell lung cancer (aNSCLC) is characterized by substantial clinical, pathological, and genomic heterogeneity, making personalized treatment strategies necessary to optimize patient outcomes. Yet, it is often unclear which treatment strategy will have the best predicted treatment outcome. Machine learning (ML) has strong potential in the challenge of predicting treatment outcomes in aNSCLC. Here, we develop OncoITE, a machine learning framework to predict individual-level treatment effects in aNSCLC. Methodologically, OncoITE predicts individual-level treatment effects by generating counterfactual predictions of time-to-next-treatment (TTNT) and overall survival (OS) across first-line treatment strategies, including chemotherapy, immunotherapy, targeted therapy, and combination regimens. OncoITE combines treatment-specific random survival forests within a T-learner architecture to account for heterogeneity in the treatment response across demographic, clinical, pathological, and genomic factors, thereby predicting the relative effectiveness of various treatment options for different endpoints. We applied OncoITE to a deidentified US-based NSCLC clinicogenomic database comprising real-world data from patients with aNSCLC (*N* = 9, 812). In a model-based analysis, patients whose observed first-line treatment was concordant with the OncoITE-selected treatment strategy showed a higher predicted TTNT under the observed treatment than discordant patients (median 332.3 vs. 187.2 days; difference 145.1 days; *p <* 0.001). A model-based counterfactual evaluation suggests that, compared to era-averaged 2013–2020 treatment practice, OncoITE-selected treatment strategies were estimated to increase the median predicted TTNT by 29.7%, corresponding to 67.5 days. OncoITE also identified patient clinical and molecular characteristics associated with differences in predicted benefit across treatment strategies. These findings suggest that OncoITE can provide personalized predictions of treatment outcomes and generate hypotheses about treatment effect heterogeneity, including mutation-specific treatment effectiveness and predictive biomarkers for identifying clinically relevant subgroups for further study.

**Legal notice:** This manuscript, including contributions from Novartis International AG, presents a new machine learning framework for analyzing patient heterogeneity, predictive biomarker discovery, and generating hypotheses about treatment effect heterogeneity in cancer. It does not constitute clinical advice, validated clinical treatment recommendations, or evidence, and should not be interpreted as supporting off-label therapeutic use. Any clinical application, implementation, or use would require independent external validation, prospective clinical evaluation, and appropriate medical, regulatory, and compliance review.

## 1 Main

Machine learning (ML) frameworks are increasingly used in oncology to integrate high-dimensional clinical, pathological, imaging, and molecular data for risk prediction, outcome forecasting, and biomarker discovery [1–3]. While such prognostic applications can provide important clinical insights, treatment selection involves questions about how outcomes may differ under alternative therapeutic strategies. In this setting, ML may support real-world evidence generation by predicting heterogeneous treatment effects from patient-level data and by identifying patient subgroups for which specific treatment strategies could be prioritized for subsequent evaluation [4, 5]. Yet, ML frameworks for this purpose remain limited [6]. Here, we develop an ML framework to predict individualized treatment outcomes for patients with advanced non-small cell lung cancer (aNSCLC).

aNSCLC is a complex disease with a 5-year survival rate typically below 10% in patients with distant metastases [7]. aNSCLC presents challenges for treatment selection due to heterogeneity across histological subtypes, genetic drivers, patient profiles, and treatment options [8]. aNSCLC treatment is complicated by variation in histology, patient fitness, and molecular alterations, which can all influence progression, tolerability, and outcomes. Furthermore, the increased number of treatment options with diverse mechanisms of action has added to the complexity of aNSCLC patient care. For example, actionable mutations such as EGFR and ALK may support targeted therapy [9], while patients without these alterations may receive chemotherapy, immunotherapy, or combinations [10–12]. The growing range of therapies therefore requires consideration of multiple clinical, pathological, and genomic factors when evaluating treatment strategies.

To optimize treatment selection, individualized predictions of treatment outcomes are needed [13–16]. However, for patients with aNSCLC, the variability in individual treatment responses in real-world settings often remains poorly understood. Standard approaches to assess treatment outcomes provide essential evidence but may not fully address individualized treatment selection in the complex aNSCLC disease and treatment landscape. Clinical trials estimate efficacy in defined populations [17–20], while real-world comparative effectiveness studies often evaluate only two treatments [9, 11], report average effects [21, 22], or examine subgroups using one characteristic at a time. These approaches may therefore provide limited insight into how outcomes vary across various treatment options in patients with complex combinations of clinical, pathological, and genomic characteristics. Consequently, it often remains unclear which treatment strategy is associated with the most favorable predicted outcome for specific subpopulations or for individual patients. Machine learning can complement existing methods by integrating these characteristics and estimating outcomes across treatment alternatives, thereby informing hypotheses for more individualized treatment evaluation.

Here, we developed OncoITE, a machine learning framework for research use that predicts individualized outcomes across first-line aNSCLC treatment strategies, including chemotherapy, immunotherapy, targeted therapy, and combination regimens (Figure 1). OncoITE estimates individualized treatment effects (ITEs) and counterfactual outcomes under alternative treatment strategies, enabling investigation of treatment-effect heterogeneity across patient demographic, clinical, pathological, and genomic factors. Methodologically, OncoITE learns the ITEs using a tailored combination of treatment-specific random survival forests [23] within a T-learner [24] architecture, while accounting for various sources of heterogeneity in the treatment response (such as tumor pathology, laboratory values, vital signs, molecular characteristics, genomic mutations). Our framework can further identify predictive biomarkers that help explain differences in the treatment outcomes in patients. Importantly, OncoITE can be applied to different cancer types, patient populations, lines of treatment, and endpoints.

**Figure 1:**
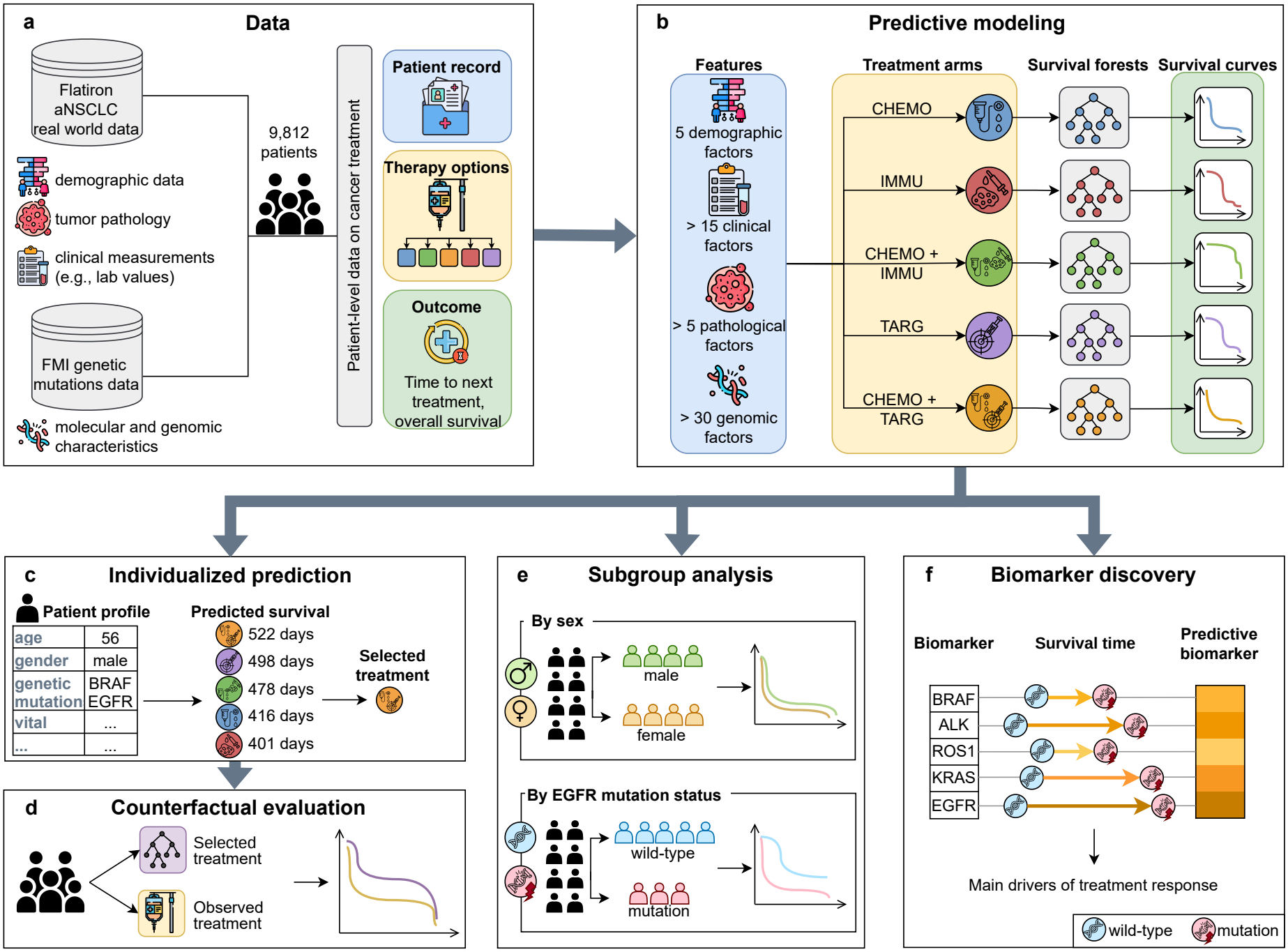
Overview of OncoITE framework. **a**, Data input are comprehensive, real-world patient records from a large-scale, deidentified nationwide (US-based) clinicogenomic database, including demographic, clinical, tumor, and genetic features, therapy options, and time-to-event outcomes (*N* = 9, 812). **b**, OncoITE predicts individual-level patient outcomes under different treatment strategies using a tailored combination of treatment-specific random survival forests [23] while accounting for various sources of heterogeneity in the treatment response. This design follows a so-called T-learner architecture [24], where separate models are trained for each treatment, which allows to accommodate arbitrary numbers of treatments while ensuring covariate-adjusted predictions in the presence of high-dimensional patient records. **c**, OncoITE predicts individualized treatment effects (ITEs) by comparing the predicted patient outcomes under each treatment. These comparisons enable individualized assessments of the predicted relative effectiveness across treatment options. **d**, Predicted outcomes under OncoITE-selected treatments are compared with predicted outcomes under the treatments observed in the dataset, in a model-based counterfactual evaluation. **e**, OncoITE assesses the treatment effect heterogeneity across specific patient subgroups to generate clinical hypotheses. **f**, OncoITE identifies factors that can explain the heterogeneity of treatment response to uncover predictive biomarkers that are linked to treatment success. Abbreviations: aNSCLC, advanced non-small cell lung cancer; FMI, Foundation Medicine Inc; CHEMO, chemotherapy; IMMU, immunotherapy; CHEMO+IMMU, chemotherapy and immunotherapy; TARG, targeted therapy; CHEMO+TARG, chemotherapy and targeted therapy.

OncoITE may support real-world evidence generation in several ways. First, it can generate hypotheses about the relative effectiveness of alternative treatment strategies for individual patient profiles. Second, it can help identify biomarker-specific patterns of predicted treatment benefit. Third, it can support the stratification of clinically relevant patient subgroups that may warrant further evaluation in future studies. These use cases position OncoITE as a methodological framework for studying treatment-effect heterogeneity and prioritizing hypotheses for future clinical research. Translation into clinical practice will require careful external validation and prospective studies.

We demonstrated our framework on a cohort of aNSCLC patients (*N* = 9, 812). We then analyzed comparative effectiveness across different treatment strategies (e.g., chemotherapy, immunotherapy, targeted therapy, and combination regimens). In a model-based analysis, patients with aNSCLC who received a treatment concordant with the OncoITE-selected treatment had significantly better predicted outcomes in terms of time-to-next-treatment (TTNT) and overall survival (OS).

## 2 Results

### 2.1 Real-world patient records with comprehensive molecular profiling

To develop our framework for predicting personalized treatment outcomes, we analyzed patients with aNSCLC derived from the Flatiron Health-Foundation Medicine NSCLC Clinicogenomic database from January 1, 2013 to September 9, 2020 (see Methods for data source details). Outcome assessment was indexed to initiation of first-line systemic therapy for advanced or metastatic disease. We initially identified *N* = 16, 357 adult patients (≥18 years) diagnosed with stage IIIB, IIIC, IVA, or IVB NSCLC, as well as patients diagnosed at earlier stages who subsequently developed recurrent or progressive disease (Figure 2a). Among these, we restricted the cohort to patients who received at least one line of systemic therapy in the advanced or metastatic setting. We focused on patients who received the following first-line therapies: chemotherapy (CHEMO), chemotherapy and immunotherapy (CHEMO+IMMU), chemotherapy and targeted therapy (CHEMO+TARG), immunotherapy alone (IMMU), or targeted therapy alone (TARG) (*N* = 9, 812). The full inclusion and exclusion criteria are described in the Methods section (Figure 2a). Patient characteristics, including demographic, clinical, pathological, and genomic factors, were used as predictors in our framework (see Supplementary Table S1).

**Figure 2:**
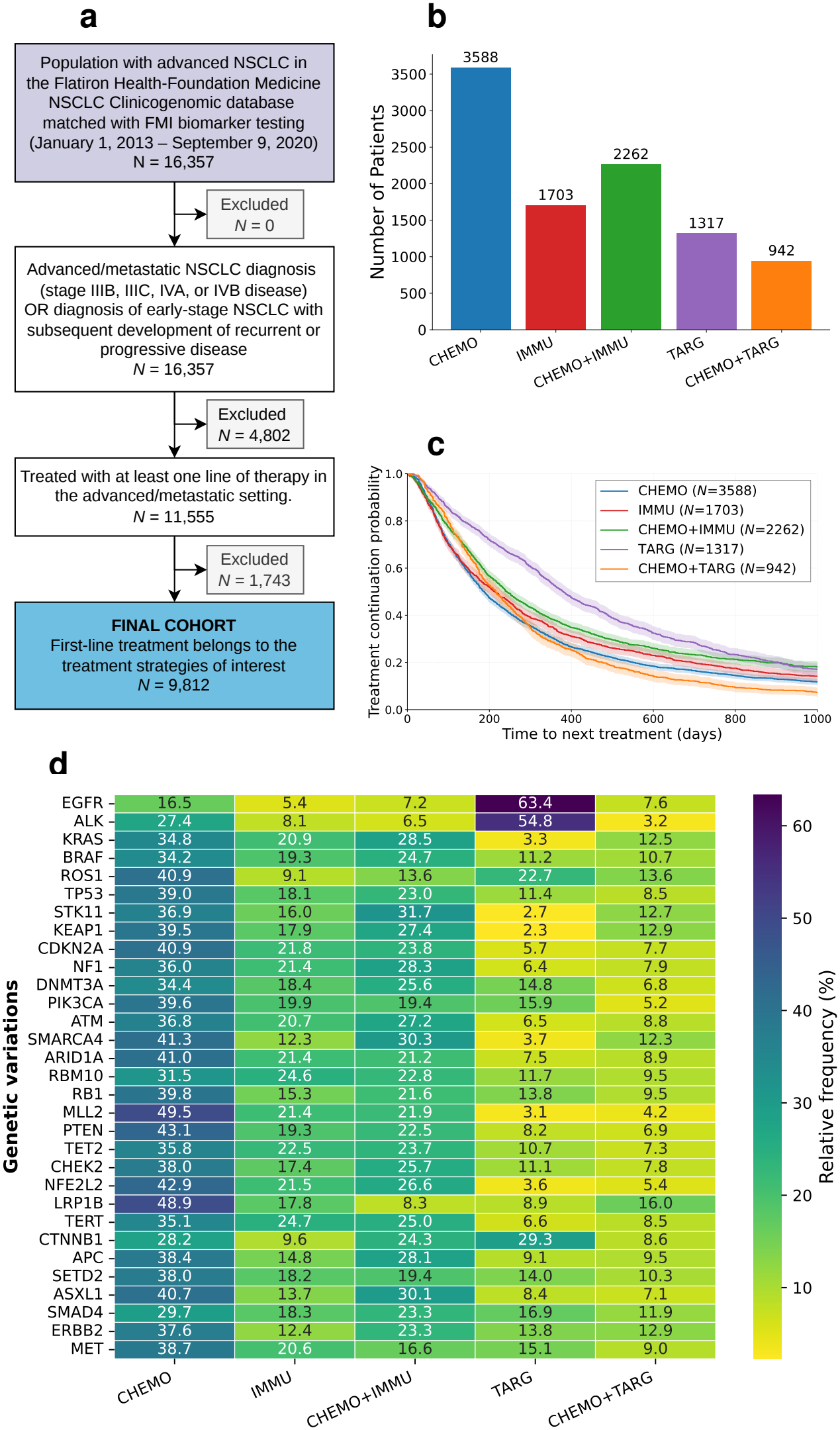
Study population with aNSCLC. **a**, Flow diagram of patient selection, showing inclusion criteria leading to the final analysis cohort. The main analysis uses all patients that received first-line treatment (*N* = 9, 812). **b**, Distribution of first-line treatment strategies. **c**, Kaplan-Meier curves for the TTNT. The TTNT is a common surrogate for progression-free-survival [25] and indicates the period of disease stability during which no further treatment was initiated. **d**, Frequency of common aNSCLC-related genomic mutations stratified by first-line treatment. Abbreviations: aNSCLC, advanced non-small cell lung cancer; CHEMO, chemotherapy; IMMU, immunotherapy; CHEMO+IMMU, chemotherapy and immunotherapy; TARG, targeted therapy; CHEMO+TARG, chemotherapy and targeted therapy.

In our cohort, treatment strategies included CHEMO (36.6 % of all first-line treatments), IMMU (17.4 %), CHEMO+IMMU (23.1 %), TARG (13.4 %), and CHEMO+TARG (9.6 %) (Figure 2b). Treatment distributions reflect standard of care and therapeutic availability at the time the data were collected; changes in the standard of care over time introduce natural variation in treatment assignment, which facilitates the analysis of heterogeneous treatment effects in real-world data. We use TTNT as a surrogate of progression-free-survival [25], which indicates the period of disease stability until initiation of subsequent treatment or death, whichever occurred first. Median TTNT for patients without censoring was 175 days (interquartile range [IQR]: 84–346 days), but showed large variation across different treatment strategies (Figure 2c). Overall, TARG had the largest median TTNT (322 days, IQR: 142–565 days), followed by CHEMO+TARG (202 days, IQR: 111–358.5) and CHEMO+IMMU (162 days, IQR: 79.2–286 days). Median OS was 336 days (IQR: 138–709 days; see Supplementary Figure S2).

Patient characteristics at baseline are presented for first-line treatment groups (Table 1). Median age at diagnosis was 69 years (IQR, 61–76), and 50.1% of patients were male. Most patients were White (68.1%) and had a smoking history (83.5%). Histology was non-squamous in 74.9%, squamous in 21.0%, and unspecified in 4.1% of patients. KRAS was the most frequent molecular alteration (26.7%), followed by EGFR (12.9%) (Figure 2d).

**Table 1:** Patient characteristics at baseline. Descriptive statistics are reported per observed treatment group. Dichotomous variables are reported as counts (with %) and continuous variables as median (with interquartile range (IQR) in parentheses). Note that we only display a subset of the most common genetic mutations, while the OncoITE framework is trained with a larger set of genetic mutations. Summary statistics for time-to-next-treatment (TTNT) and overall survival (OS) are presented for patients without censoring. Some categories are unknown or omitted for deidentification, so counts need not sum to the column total.

|  | **All** | **By treatment** |  |  |  |  |
|  |  | **CHEMO** | **IMMU** | **CHEMO+IMMU** | **TARG** | **CHEMO+TARG** |
|  | *N* = 9,812 | *N* = 3,588 | *N* = 1,703 | *N* = 2,262 | *N* = 1,317 | *N* = 942 |
|---|---|---|---|---|---|---|
| Age at diagnosis | 69.0 (61.0–76.0) | 68.0 (61.0–75.0) | 72.0 (64.0–79.0) | 70.0 (63.0–75.0) | 68.0 (59.0–76.0) | 66.0 (58.0–72.0) |
| Sex |  |  |  |  |  |  |
| Male | 4,915 (50.1%) | 1,915 (53.4%) | 827 (48.6%) | 1,246 (55.1%) | 478 (36.3%) | 449 (47.7%) |
| Female | 4,897 (49.9%) | 1,673 (46.6%) | 876 (51.4%) | 1,016 (44.9%) | 839 (63.7%) | 493 (52.3%) |
| Smoking status |  |  |  |  |  |  |
| History of smoking | 8,189 (83.5%) | 3,150 (87.8%) | 1,559 (91.5%) | 2,046 (90.5%) | 672 (51.0%) | 762 (80.9%) |
| No history of smoking | 1,610 (16.4%) | 432 (12.0%) | 142 (8.3%) | 216 (9.5%) | 643 (48.8%) | 177 (18.8%) |
| Race/ethnicity |  |  |  |  |  |  |
| White | 6,686 (68.1%) | 2,469 (68.8%) | 1,220 (71.6%) | 1,524 (67.4%) | 814 (61.8%) | 659 (70.0%) |
| Black or African American | 636 (6.5%) | 245 (6.8%) | 101 (5.9%) | 161 (7.1%) | 65 (4.9%) | 64 (6.8%) |
| Asian | 295 (3.0%) | 79 (2.2%) | 19 (1.1%) | 36 (1.6%) | 142 (10.8%) | 19 (2.0%) |
| Other | 1,428 (14.6%) | 504 (14.0%) | 240 (14.1%) | 338 (14.9%) | 203 (15.4%) | 143 (15.2%) |
| Histological subtype |  |  |  |  |  |  |
| Non-squamous NSCLC | 7,346 (74.9%) | 2,346 (65.4%) | 1,162 (68.2%) | 1,721 (76.1%) | 1,244 (94.5%) | 873 (92.7%) |
| Squamous NSCLC | 2,061 (21.0%) | 1,083 (30.2%) | 469 (27.5%) | 428 (18.9%) | 44 (3.3%) | 37 (3.9%) |
| NSCLC, not otherwise specified | 405 (4.1%) | 159 (4.4%) | 72 (4.2%) | 113 (5.0%) | 29 (2.2%) | 32 (3.4%) |
| No. of lines of therapy received |  |  |  |  |  |  |
| 1 | 5,213 (53.1%) | 1,519 (42.3%) | 1,140 (66.9%) | 1,614 (71.4%) | 675 (51.3%) | 265 (28.1%) |
| 2 | 2,304 (23.5%) | 1,018 (28.4%) | 347 (20.4%) | 379 (16.8%) | 305 (23.2%) | 255 (27.1%) |
| ≥3 | 2,295 (23.4%) | 1,051 (29.3%) | 216 (12.7%) | 269 (11.9%) | 337 (25.6%) | 422 (44.8%) |
| PD-L1 score | 0.05 (0.00–0.50) | 0.01 (0.00–0.50) | 0.50 (0.01–0.80) | 0.01 (0.00–0.50) | 0.01 (0.00–0.45) | 0.00 (0.00–0.20) |
| Mutations |  |  |  |  |  |  |
| ALK | 62 (0.6%) | 17 (0.5%) | 5 (0.3%) | <5 (<0.2%) | 34 (2.6%) | <5 (<0.5%) |
| EGFR | 1,269 (12.9%) | 209 (5.8%) | 69 (4.1%) | 91 (4.0%) | 804 (61.0%) | 96 (10.2%) |
| ROS1 | 22 (0.2%) | 9 (0.3%) | <5 (<0.3%) | <5 (<0.2%) | 5 (0.4%) | <5 (<0.5%) |
| KRAS | 2,618 (26.7%) | 910 (25.4%) | 548 (32.2%) | 747 (33.0%) | 86 (6.5%) | 327 (34.7%) |
| BRAF | 430 (4.4%) | 147 (4.1%) | 83 (4.9%) | 106 (4.7%) | 48 (3.6%) | 46 (4.9%) |
| Time-to-next-treatment (TTNT) | 175.0 (84.0–346.0) | 154.0 (77.0–311.0) | 151.0 (71.5–334.5) | 162.0 (79.2–286.0) | 322.0 (142.0–565.0) | 202.0 (111.0–358.5) |
| Overall survival (OS) | 336.0 (138.0–709.0) | 368.5 (156.0–768.0) | 239.5 (90.0–540.5) | 219.0 (92.0–430.0) | 546.0 (257.0–984.0) | 544.5 (247.2–1,005.8) |

NSCLC, non–small cell lung cancer; CHEMO, chemotherapy; IMMU, immunotherapy; CHEMO+IMMU, chemotherapy and immunotherapy; TARG, targeted therapy; CHEMO+TARG, chemotherapy and targeted therapy.

### 2.2 The OncoITE framework

We developed OncoITE, a ML framework to predict ITEs in aNSCLC (Fig. 1). OncoITE is designed to predict personalized treatment strategies and to generate data-driven hypotheses that can help expand the clinical evidence base in real-world settings where randomized controlled trials are limited. In practice, treatment strategies, such as CHEMO, IMMU, CHEMO+IMMU, TARG, and CHEMO+TARG, are chosen before determining drugs, dosages, or schedules. Predicting the relative effectiveness of the treatment strategies requires the consideration of various patient- and disease-specific characteristics, such as demographic, clinical, pathological, and genomic factors (see Supplementary Table S1), including age, gender, race, smoking status, Eastern Cooperative Oncology Group (ECOG) performance status, laboratory data, sites of metastases, and mutations related to NSCLC.

To predict personalized treatment outcomes, OncoITE generates counterfactual predictions of patient outcomes for each treatment strategy. The primary outcome predicted by OncoITE is TTNT, a surrogate for progression-free survival [25], which reflects the period during which the cancer remains stable and no new treatments are required. By comparing the predicted TTNT across treatment groups, OncoITE identifies, for each patient, the treatment with the highest predicted benefit. Furthermore, OS was also evaluated (see Supplementary Figures S3–S7).

Methodologically, OncoITE uses a T-learner-inspired [24] causal machine learning approach [4] to predict outcomes under alternative treatments. It fits a separate random survival forest [23] for each treatment group and compares predicted outcomes across options to estimate ITEs. The OncoITE architecture offers several advantages that are particularly relevant in the clinical context of aNSCLC: (i) it naturally accommodates high-dimensional, real-world patient data and yields covariate-adjusted survival predictions; (ii) it naturally supports settings with more than two treatment options; and (iii) it learns complex, nonlinear heterogeneity in survival outcomes across treatments, thereby capturing how treatment effectiveness varies across patient-specific demographic, clinical, pathological, and genomic characteristics, which enables the estimation of ITEs.

### 2.3 Comparison of observed and OncoITE-selected treatments

Using our OncoITE framework, we analyzed how often each treatment regimen was predicted to have the best outcome across patients (Supplementary Table S2). The treatment strategy most frequently predicted to have the best outcome was CHEMO+IMMU (34.4%), followed by TARG (25.6%), IMMU (20.7%), CHEMO (12.2%), and CHEMO+TARG (7.1%). At the cohort level, assigning patients to the treatment strategy predicted to have the best outcome would correspond to more frequent use of TARG (+12.2 pp) and CHEMO+IMMU (+11.3 pp) relative to observed treatment use in the dataset. These differences should be interpreted cautiously, as treatment availability and clinical guidelines evolved over the study period and not all treatment options were uniformly available at all times, including the increasing use of immunotherapy in later years (e.g., from 2017 onward [12]). Nevertheless, the observed shifts suggest that OncoITE may help identify patient subgroups for whom specific treatment strategies are associated with more favorable predicted outcomes and may therefore warrant further clinical investigation. Assigning each patient to the strategy with the most favorable predicted outcome would reduce CHEMO use by 24.4 percentage points relative to observed practice. This difference may partly reflect earlier periods in the dataset, when immunotherapy and combination regimens were less widely used.

We next assessed the predicted benefit of assigning patients to the treatment strategy that OncoITE predicted to have the best outcome by comparing predicted TTNT under the observed versus OncoITE-selected treatments. Scatterplots of individual patients show that, across all treatment subgroups, the predicted TTNT under the OncoITE-selected strategy is longer than under the observed treatment, with all points lying on or above the parity line (Figure 3a). The largest predicted increase in TTNT was observed in the subgroup of patients who had received CHEMO+TARG, where the OncoITE-selected treatments yielded a mean predicted increase of 166.4 days (*p <* 0.001, based on a one-sided Wilcoxon signed-rank test). Patients treated with CHEMO and IMMU showed predicted increases of 162 days and 148.3 days, respectively (*p <* 0.001). For patients observed on CHEMO+IMMU and TARG, predicted increases were 55 days and 4.3 days, respectively (*p <* 0.001) (Figure 3b). Given the retrospective, observational nature of the data, these comparisons are exploratory and hypothesis-generating (see Methods). Collectively, these results illustrate how OncoITE can identify patient profiles for which alternative treatment strategies have extended predicted TTNT compared with the treatment observed in clinical practice.

**Figure 3:**
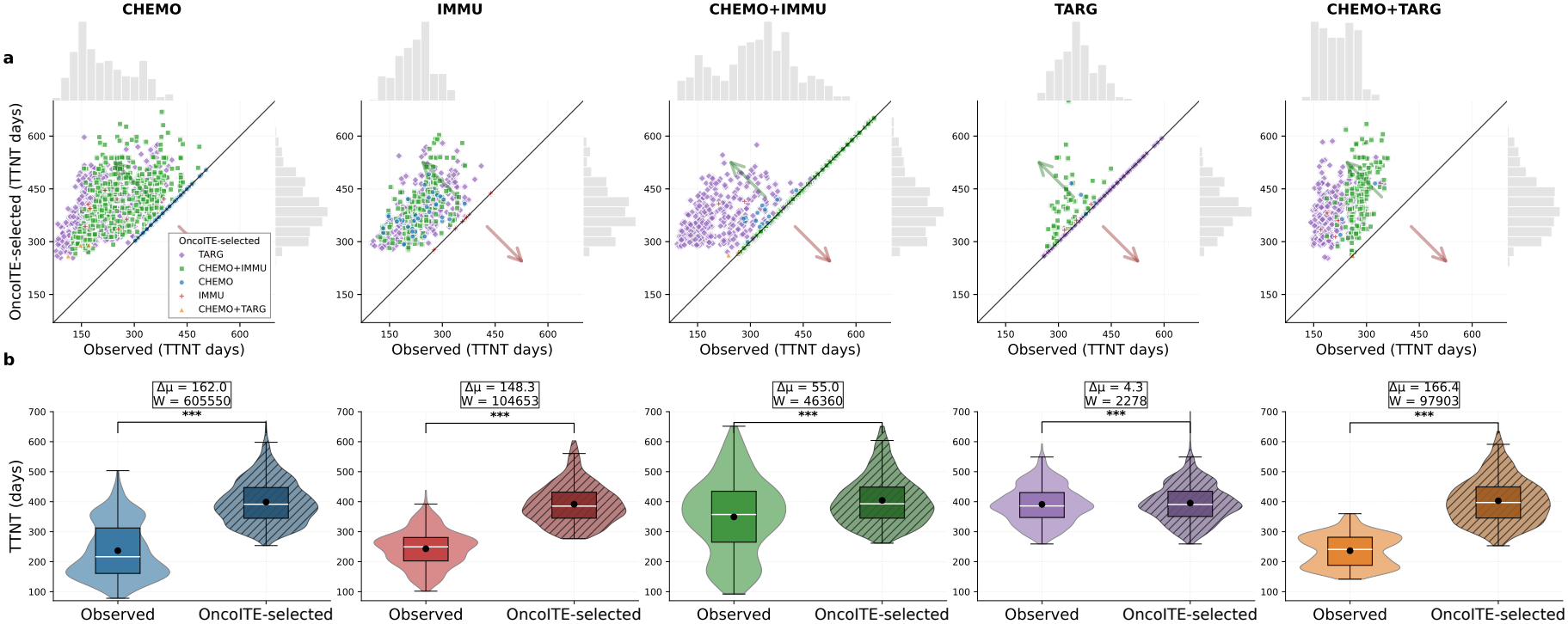
Comparison of observed and OncoITE-selected treatment strategies in aNSCLC patients. **a**, Scatter plots show the predicted outcome (TTNT) under observed versus OncoITE-selected treatment strategy. Each of the five scatterplots displays the subset of patients who have actually received the respective first-line treatment. Each point represents an individual patient, with marker color/shape indicating the treatment selected by OncoITE. The diagonal line denotes parity (i.e., no difference between observed and OncoITE-selected treatment), while points above the line indicate a longer predicted TTNT under the OncoITE-selected treatment. **b**, Violin plots show the predicted outcome distribution under observed versus selected treatment within each treatment subgroup. Statistical comparisons were performed using a one-sided Wilcoxon signed-rank test for paired samples, testing whether the median within-subject difference in predicted TTNT (i.e., predicted under the OncoITE-selected treatment minus predicted under the received treatment) was greater than zero. Statistical significance is indicated by asterisks (*^∗^p <* 0.05, *^∗∗^p <* 0.01, *^∗∗∗^p <* 0.001).

In a counterfactual simulation, we compared predicted TTNT under the observed treatment with that under the OncoITE-selected treatment. Patients whose observed treatment matched the OncoITE-selected treatment (concordant) had significantly longer predicted TTNT than those whose treatment did not (discordant) (median 332.3 vs. 187.2 days, a difference of 145.1 days; one-sided Mann–Whitney *U* test, *p <* 0.001) (Supplementary Figure S1).

### 2.4 Characteristics of treatment responders

For a given treatment, responders are defined as patients for whom that specific treatment is predicted to yield the most favorable outcome among all treatment options. Based on the OncoITE-selected treatment strategy for each patient, we inspect the characteristics of predicting treatment responders. Patient characteristics varied across these groups, reflecting substantial heterogeneity in predictive treatment effectiveness across the population (Table 2). While the ages at diagnosis were comparable between responder groups, responders to TARG and CHEMO+TARG were slightly younger, with a median age at diagnosis of 68 (IQR: 59–76) and 67 (IQR: 60–73) years, respectively. Sex distribution was overall balanced within the cohort (50.1% male), but the individual responder groups showed differences. For example, IMMU responders were predominantly male (62.8%), while TARG responders were predominantly female (60.5%). Smoking history was present in 83.5% of the overall cohort, but was substantially less frequent among TARG responders (47.3%). In contrast, nearly all patients in the IMMU group (99.5%) reported a history of smoking, with slightly fewer among the CHEMO (96.6%), CHEMO+TARG (95.4%), and CHEMO+IMMU (93.6%). Histologically, non-squamous NSCLC was predominant in the overall cohort (74.9%) and was even more frequent in TARG (93.6%) and CHEMO+TARG (90.8%) responders. Squamous NSCLC was present in 21.0% of the overall cohort, but more frequent among CHEMO (39.9%) and IMMU (30.8%) responders and least common among TARG (3.7%) and CHEMO+TARG (4.3%) responders.

**Table 2:** Characteristics of predicted treatment responders. The analysis examines sources of heterogeneity in predicted treatment effectiveness by reporting patient characteristics for groups of treatment responders. For a given treatment, responders are defined as patients for whom that specific treatment is predicted to yield the most favorable outcome among all treatment options. The table compares patient characteristics across subpopulations where specific treatments are most effective in prolonging TTNT. Descriptive statistics are reported per treatment group. Dichotomous variables are reported as counts (% in parentheses) and continuous variables as median (interquartile range (IQR) in parentheses). Note that we only display a subset of most common genetic mutations, while the OncoITE framework is trained with a larger set of genetic mutations. Some categories are unknown or omitted for deidentification, so counts need not sum to the column total.

|  | **All** | **By treatment** |  |  |  |  |
|  |  | **CHEMO** | **IMMU** | **CHEMO+IMMU** | **TARG** | **CHEMO+TARG** |
|  | *N* = 9,812 | *N* = 1,198 | *N* = 2,033 | *N* = 3,373 | *N* = 2,516 | *N* = 692 |
|---|---|---|---|---|---|---|
| Age at diagnosis | 69.0 (61.0–76.0) | 70.0 (63.0–76.0) | 69.0 (62.0–76.0) | 70.0 (62.0–76.0) | 68.0 (59.0–76.0) | 67.0 (60.0–73.0) |
| Sex |  |  |  |  |  |  |
| Male | 4,915 (50.1%) | 552 (46.1%) | 1,277 (62.8%) | 1,703 (50.5%) | 993 (39.5%) | 390 (56.4%) |
| Female | 4,897 (49.9%) | 646 (53.9%) | 756 (37.2%) | 1,670 (49.5%) | 1,523 (60.5%) | 302 (43.6%) |
| Smoking status |  |  |  |  |  |  |
| History of smoking | 8,189 (83.5%) | 1,157 (96.6%) | 2,023 (99.5%) | 3,158 (93.6%) | 1,191 (47.3%) | 660 (95.4%) |
| No history of smoking | 1,610 (16.4%) | 41 (3.4%) | 8 (0.4%) | 212 (6.3%) | 1,317 (52.3%) | 32 (4.6%) |
| Race/ethnicity |  |  |  |  |  |  |
| White | 6,686 (68.1%) | 888 (74.1%) | 1,425 (70.1%) | 2,311 (68.5%) | 1,576 (62.6%) | 486 (70.2%) |
| Black or African American | 636 (6.5%) | 71 (5.9%) | 121 (6.0%) | 249 (7.4%) | 149 (5.9%) | 46 (6.6%) |
| Asian | 295 (3.0%) | 19 (1.6%) | 17 (0.8%) | 50 (1.5%) | 205 (8.1%) | <5 (<0.7%) |
| Other | 1,428 (14.6%) | 149 (12.4%) | 294 (14.5%) | 509 (15.1%) | 387 (15.4%) | 89 (12.9%) |
| Histological subtype |  |  |  |  |  |  |
| Non-squamous NSCLC | 7,346 (74.9%) | 681 (56.8%) | 1,301 (64.0%) | 2,381 (70.6%) | 2,355 (93.6%) | 628 (90.8%) |
| Squamous NSCLC | 2,061 (21.0%) | 478 (39.9%) | 627 (30.8%) | 832 (24.7%) | 94 (3.7%) | 30 (4.3%) |
| NSCLC, not otherwise specified | 405 (4.1%) | 39 (3.3%) | 105 (5.2%) | 160 (4.7%) | 67 (2.7%) | 34 (4.9%) |
| PD-L1 score | 0.05 (0.00–0.50) | 0.05 (0.00–0.60) | 0.10 (0.00–0.60) | 0.05 (0.00–0.60) | 0.01 (0.00–0.50) | 0.00 (0.00–0.10) |
| Mutations |  |  |  |  |  |  |
| ALK | 62 (0.6%) | <5 (<0.4%) | 9 (0.4%) | 12 (0.4%) | 37 (1.5%) | <5 (<0.7%) |
| EGFR | 1,269 (12.9%) | 11 (0.9%) | <5 (<0.2%) | 80 (2.4%) | 1,177 (46.8%) | <5 (<0.7%) |
| ROS1 | 22 (0.2%) | <5 (<0.4%) | <5 (<0.2%) | 9 (0.3%) | 8 (0.3%) | <5 (<0.7%) |
| KRAS | 2,618 (26.7%) | 311 (26.0%) | 657 (32.3%) | 1,072 (31.8%) | 312 (12.4%) | 266 (38.4%) |
| BRAF | 430 (4.4%) | 39 (3.3%) | 89 (4.4%) | 169 (5.0%) | 102 (4.1%) | 31 (4.5%) |

Abbreviations: NSCLC, non-small cell lung cancer; CHEMO, chemotherapy; IMMU, immunotherapy; CHEMO+IMMU, chemotherapy and immunotherapy; TARG, targeted therapy; CHEMO+TARG, chemotherapy and targeted therapy.

Mutational profiling revealed that EGFR (12.9%) and KRAS (26.7%) were the most frequent alterations overall. At the level of responder groups, EGFR mutations were more frequent among TARG responders (46.8%), while KRAS mutations were most prevalent among CHEMO+TARG, IMMU, and CHEMO+IMMU responders (38.4%, 32.3%, and 31.8%, respectively).

Together, these distributions indicate that OncoITE can capture clinically meaningful heterogeneity. IMMU responders were typically males with a history of smoking and KRAS mutations. CHEMO+IMMU responders were older patients with a history of smoking, non-squamous histological subtype, and KRAS mutations. CHEMO+TARG responders were younger, predominantly male patients, with non-squamous histological subtype that carried KRAS mutations. In contrast, TARG was predominantly OncoITE-selected for younger, female patients with EGFR mutations, no history of smoking, and non-squamous histological subtype. CHEMO responders were predominantly older, female patients characterized by a history of smoking.

### 2.5 Subgroup-specific treatment responses

We conducted subgroup analyses to determine whether the treatment benefits predicted by OncoITE varied across clinically relevant patient subgroups. Subgroup-specific differences revealed demographic, clinical, and genomic characteristics associated with predicted treatment benefit (Figure 4a-b). The greatest difference was observed in the smoking-specific subgroups, where non-smokers showed a higher predicted benefit from TARG than smokers (median TTNT: 377 vs. 339 days; 38-day difference). IMMU also showed a higher predicted benefit for non-smokers (15-day difference in median TTNT). Gender-specific differences show that overall, female patients had a slightly longer median TTNT than male patients across all treatments. The largest gender gap was for CHEMO+IMMU (17-day longer median TTNT in females). TARG showed the best predicted outcome in both males and females (median TTNT: 339 days vs. 350 days). With respect to histology, non-squamous histology patients benefit more from IMMU than squamous patients (median TTNT: 224 vs. 208 days; 16-day difference), while the opposite effect is observed in CHEMO (175 vs. 189 days; −14 day difference), indicating a higher predicted benefit for squamous patients. The difference between age groups (≤ 69 vs. *>* 69 years) was modest, with the highest age-specific difference observed for CHEMO (175 vs. 182 days; 7-day difference), indicating a slightly higher predicted benefit in older patients.

**Figure 4:**
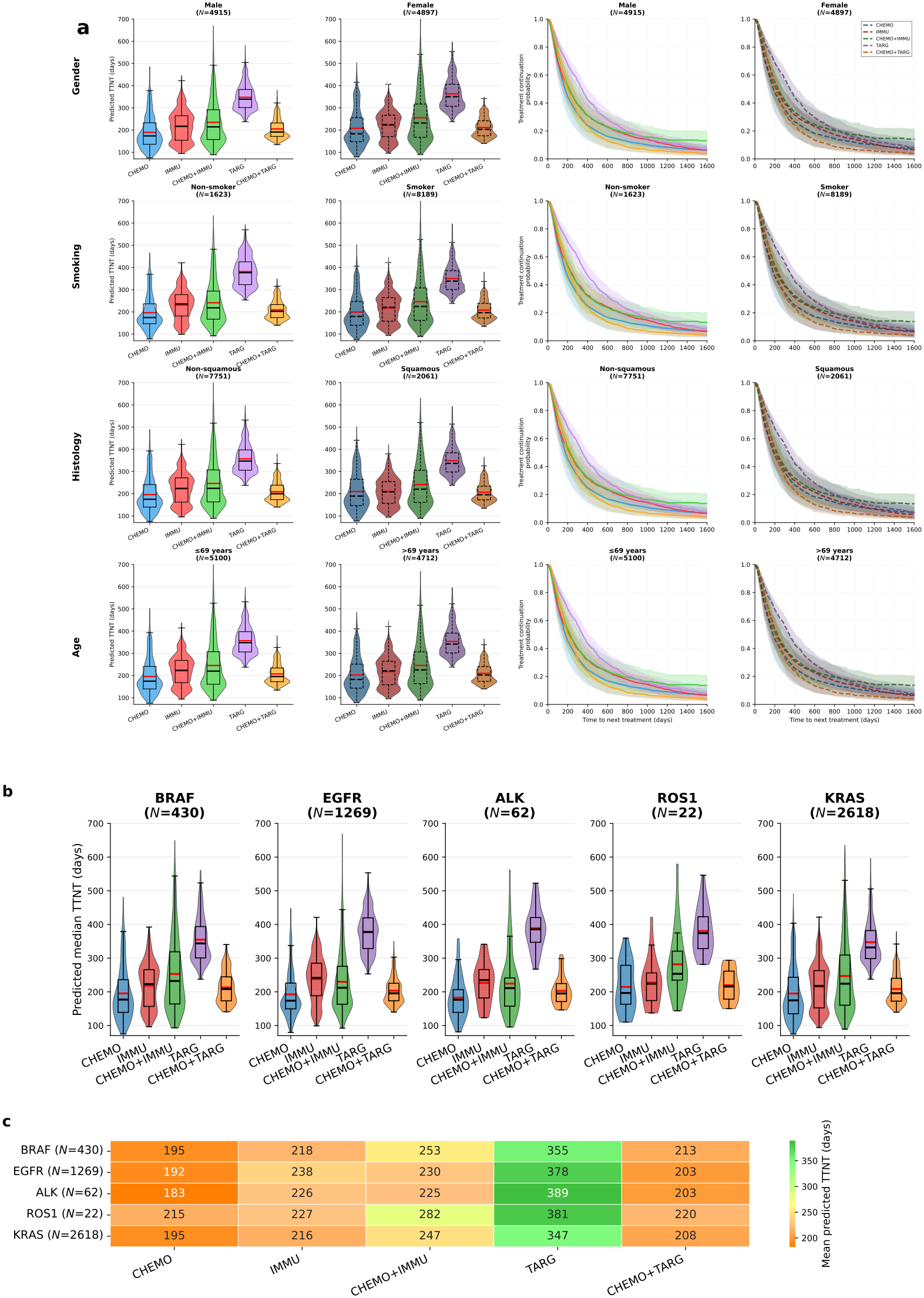
Subgroup analysis across demographic and genomic factors. Analysis of OncoITE-predicted treatment stratified by key demographic (age, sex, smoking status) and genomic subgroups (BRAF, EGFR, ALK, ROS1, KRAS). **a**, Violin plots show the distribution of predicted TTNT (in days) across treatment strategies and demographic/clinical subgroups. **b**, Violin plots show the distribution of predicted TTNT (in days) across treatment strategies and biomarker subgroups. **c**, The heatmap displays the mean predicted TTNT for all subgroup-treatment combinations to characterize heterogeneity in response patterns across genomic factors.

Genomic stratification further revealed different molecular response patterns (Figure 4b-c). The overall best predicted outcome was achieved from TARG across all mutations, with ALK-mutant tumors showing the highest average TTNT (389 days). The largest contrasts under TARG treatment were observed between ALK and KRAS mutations (average TTNT: 389 vs. 347 days; 42-day difference) and between ALK and BRAF (389 vs. 355 days; 34-day difference). Although ROS1-mutant tumors also show high differences relative to other mutations under TARG (34-day difference to KRAS) and CHEMO+IMMU (57-day difference to ALK and 52-day difference to EGFR), these estimates are constrained by the limited number of observations (*N* = 22).

Together, these findings demonstrate that OncoITE captures heterogeneity across both demographic and genomic dimensions, thereby supporting insights that can identify treatment-specific advantages.

### 2.6 Identifying predictive biomarkers

To evaluate the utility of OncoITE in identifying biomarkers associated with treatment effectiveness, we compared predicted TTNT between patients carrying individual mutations and those with wild-type alleles (Figure 5). ALK, EGFR, and ROS1 mutations were predictive of an improved average TTNT under TARG (+26 to +34 days) vs. wild-type, respectively, which aligns with established oncogenic dependencies. Several additional mutations showed treatment-specific patterns. ROS1, ASXL1, ERBB2, and TET2 were associated with a predicted benefit, particularly under CHEMO + IMMU (+15 to +37 days), whereas EGFR showed a benefit under IMMU (+21 days), and MLL2 and ROS1 under CHEMO (+16 to +17 days). In contrast, mutations in SMARCA4, TP53, STK11, and KEAP1 were associated with shorter predicted TTNT across most treatment strategies (up to −17 days), consistent with their known association with aggressive or treatment-resistant disease phenotypes in aNSCLC [26]. These findings illustrate how OncoITE can be used to identify potential predictive biomarkers. Because these biomarker–treatment associations arise from many simultaneous comparisons without formal multiplicity correction, they should be interpreted as exploratory and hypothesis-generating rather than confirmatory.

**Figure 5:**
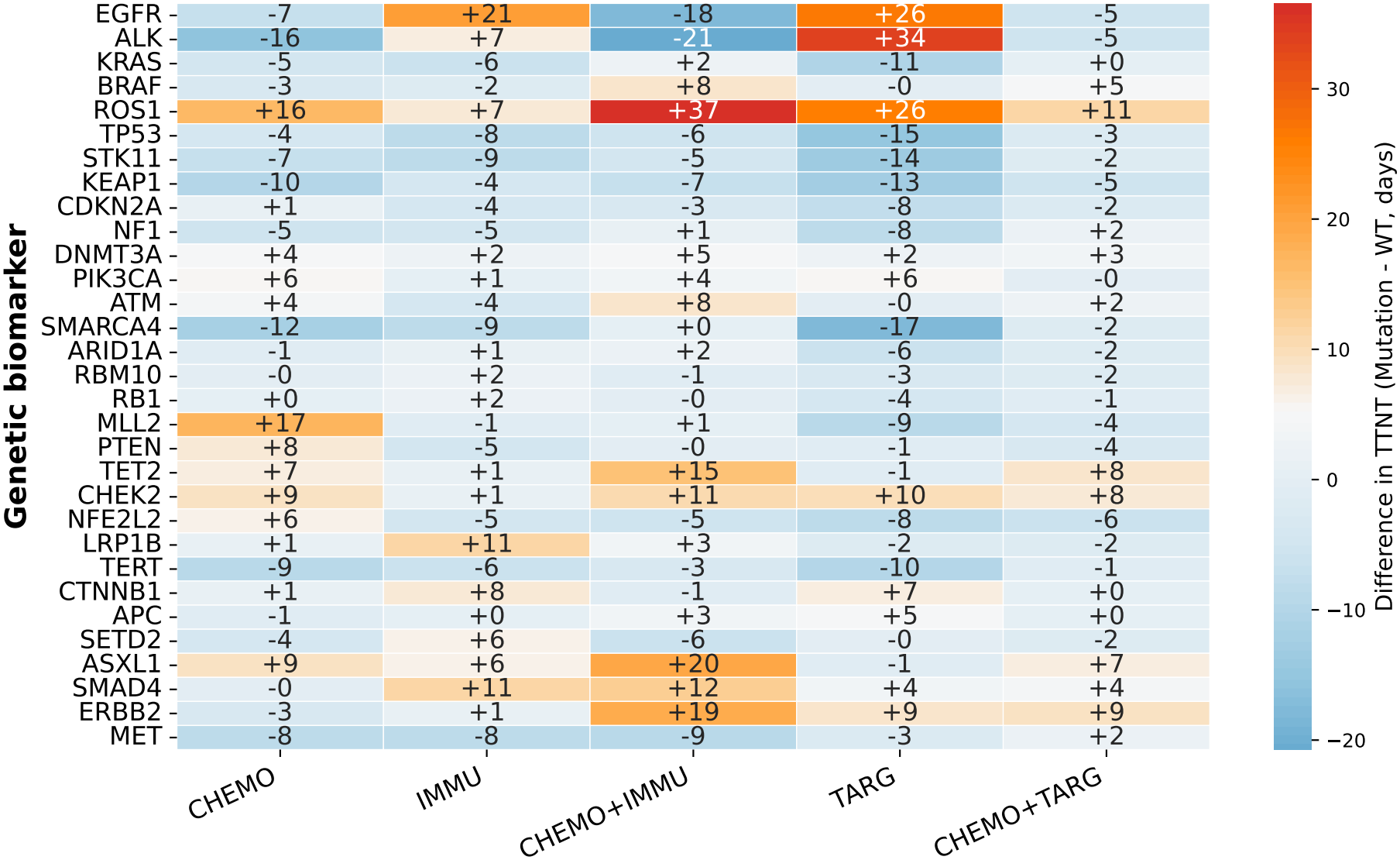
OncoITE can help identify predictive genomic biomarkers of treatment-specific benefit. Heatmap shows the difference in mean predicted TTNT (mutation minus wild-type, in days) for the genomic biomarkers used as model inputs across treatment strategies. Positive values (red) indicate better outcomes among patients having the mutation compared to wild-type, while negative values (blue) indicate worse outcomes.

### 2.7 Counterfactual evaluation of OncoITE-personalized treatment strategies

We performed a counterfactual evaluation [5] where we compare the predicted TTNT under different treatment assignment policies (Figure 6). The observed policy reflects the treatment administered in routine clinical practice (i.e., as recorded in the dataset). The OncoITE policy assigns each patient the treatment with the highest predicted benefit under a reliability constraint defined by the estimated propensity score (see Methods section). The median TTNT under the OncoITE-selected strategy was 294.8 days, compared to 227.3 days under the observed policy, which corresponds to an OncoITE-predicted improvement in medians of +67.5 days (29.7%). These findings suggest that OncoITE can generate data-driven hypotheses about personalized treatment strategies that can then be validated in independent cohorts and prospective studies.

**Figure 6:**
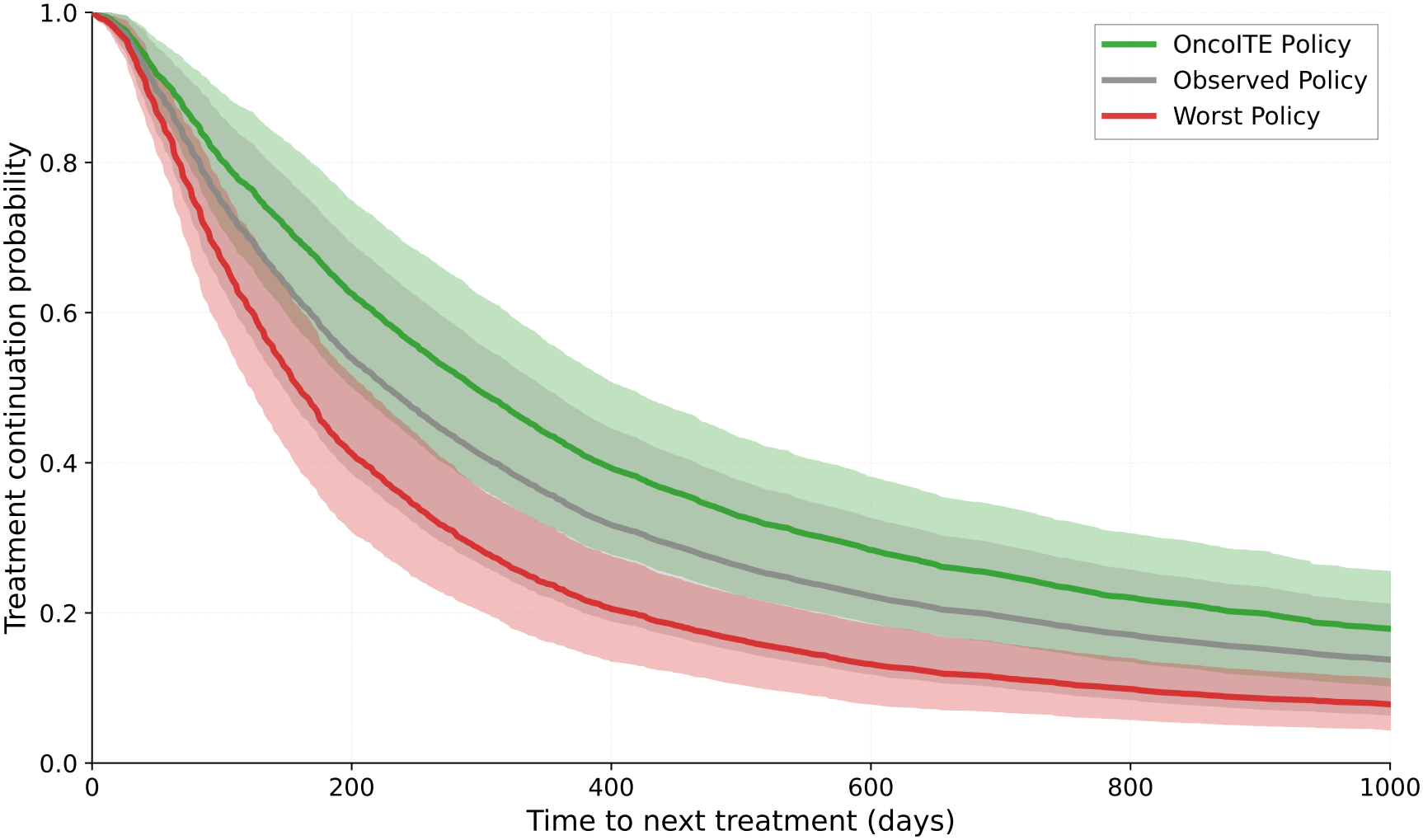
Counterfactual evaluation of OncoITE-selected treatment strategies. Curves showing population-level predicted survival under three treatment policies: the OncoITE-selected treatment (green), the observed treatment strategy (gray), and a worst-case (red) treatment strategy. The OncoITE-selected policy represents the counterfactual scenario in which each patient receives the treatment with the highest OncoITE-predicted benefit. The observed policy reflects the treatment administered in routine clinical practice as recorded in the dataset. To demonstrate the internal consistency, a worst-case policy is shown, which assigns each patient the treatment with the lowest predicted benefit. Shaded regions indicate the pointwise mean ±1 standard deviation of the patient-level predicted survival probabilities, reflecting between-patient variability.

### 2.8 Extension to OS endpoint

Our framework is highly flexible and can be applied to different clinical endpoints. To support the robustness of our findings, we performed additional analyses using OS as an alternative endpoint (Supplementary Figures S2–S7). In the counterfactual policy evaluation, the OncoITE-selected treatment strategy resulted in a predicted median OS of 672.0 days. For comparison, the observed treatment had a predicted median OS of 541.6 days. This corresponds to a predicted improvement in medians of 130.4 days (Supplementary Figure S6). Stratified by observed treatment (Supplementary Figure S3), the predicted improvement under the OncoITE-selected treatment (defined as the difference in mean OS between the OncoITE-selected and the observed treatment) was largest for patients treated with IMMU (+346.5 days) and CHEMO+IMMU (+333.8 days), followed by CHEMO (+190.6 days) and CHEMO+TARG (+149.8 days). For patients treated with TARG, OncoITE-selected treatment frequently coincided with the observed treatment, resulting in a similar outcome (+16.8 days).

Overall, there was 52.5% agreement between the treatment strategies selected by OncoITE using TTNT and OS as endpoints (Cohen’s kappa *κ* = 0.43, SE = 0.005).

## 3 Discussion

Machine learning may support cancer research through survival prediction and risk stratification [1–3]. OncoITE extends these applications by estimating individualized outcomes across alternative treatment strategies, supporting hypothesis generation on treatment-effect heterogeneity and potential predictive biomarkers. In this dataset, the framework captured variation in predicted outcomes across demographic, clinical, pathological, and genomic profiles.

Our framework provides a foundation for advancing clinical evidence generation in oncology, including aNSCLC. OncoITE highlights substantial heterogeneity in treatment effectiveness across patient populations. These findings align with the established indications for targeted therapies, which apply to small subgroups with specific biomarkers, such as EGFR mutations or ALK translocations [27]. Although immunotherapy has shown recent success [12], its clinical benefits remain concentrated in select patient groups and may be accompanied by toxicity risks [28]. OncoITE may help confirm established clinical evidence on treatment effectiveness in real-world patient subgroups and settings and generate hypotheses about profiles associated with more favorable predicted outcomes across immunotherapy, targeted therapy, chemotherapy, and combination regimens. For example, consistent with established clinical evidence, OncoITE suggests that female patients with EGFR mutations and no history of smoking may have a larger benefit from targeted therapy. In addition, OncoITE provides insights into the potential value of combining targeted therapy with chemotherapy. For example, using OncoITE, predicted responders of CHEMO+TARG were predominantly male patients with non-squamous histological subtype that carried KRAS mutations, which indicates that this subgroup of patients may experience improved outcomes with a combination therapy. This reflects that the interaction between genomic alterations and immune-related pathways may influence the effectiveness of combination therapies, such as targeted therapy with chemotherapy.

OncoITE further enables the exploration of candidate predictive biomarkers associated with treatment-specific differences in predicted outcomes. In contrast to prognostic biomarkers, which are associated with disease progression independent of therapy, predictive biomarkers describe features that may modify the relative effectiveness of a specific treatment. Consistent with clinical trials [29, 30], ALK, EGFR, and ROS1 mutations were found to be associated with both better predicted OS and longer predicted TTNT under TARG therapy, after adjusting for a variety of demographic, clinical, and genomic covariates. The clinical characteristics observed among predicted TARG responders were younger age, female sex, non-squamous histology, no smoking history, and a higher prevalence of EGFR mutations. Additionally, our analysis reveals other biomarker patterns, including EGFR under IMMU therapy, and ROS1, ASXL1, and ERBB2 under CHEMO+IMMU. Unlike traditional oncology biomarker discovery frameworks [31], which focus on linear associations and are limited to identifying single-dimensional biomarkers, the use of ML in OncoITE allows to identify multi-dimensional biomarkers, such as interactions among multiple genomic mutations in immune-associated pathways. This capability can support in biomarker discovery, guide target identification, and improve clinical trial designs by identifying genomic subtypes or patient groups likely to benefit from specific treatments.

OncoITE introduces a tailored causal ML framework to predict individualized outcomes of anticancer treatments. While traditional predictive ML is commonly used in oncology to forecast risks or outcomes (such as detecting cancer presence from mammograms or predicting the likelihood of recurrence) [1–3], these approaches do not model the effect of interventions. As a result, traditional predictive ML cannot distinguish whether observed differences in outcomes are due to a treatment or merely associated with it. In contrast, causal ML methods are explicitly needed to model the cause-effect relationships between treatments and outcomes to capture treatment effects, which allows to answer ‘what if’ questions of how patient outcomes change under alternative treatment strategies [32, 33].

Methodologically, our OncoITE framework offers three key strengths that are particularly important for precision oncology. First, OncoITE accommodates high-dimensional real-world data, including rich clinical and genomic profiles, to generate covariate-adjusted survival predictions. Unlike traditional predictive ML, OncoITE is thus carefully designed to analyze real-world data in oncology where variables like the ECOG performance status act as confounders [34] and require proper adjustment [33]. Second, OncoITE naturally supports settings with multiple treatment comparisons rather than being limited to binary comparisons, thus reflecting the clinical reality that patients with aNSCLC are often eligible for several therapeutic strategies. Third, OncoITE explicitly models heterogeneous treatment effects by learning complex, nonlinear interactions between treatments and patient characteristics (e.g., interaction between genomic alterations and immune-related pathways), thereby capturing between-patient variability in treatment response rather than relying on population-average effects to make individualized predictions of treatment effects.

In this evaluation, OncoITE should be viewed as an ML methodological framework aimed at understanding patient heterogeneity and generating hypotheses for future research. Limitations include cohort selection constraints, handling of missing data, treatment group aggregation, and the need for independent external validation. Furthermore, the analyses do not establish clinical utility for individualized treatment selection without validation, and the findings should not be interpreted as treatment recommendations or support for off-label therapeutic use without any further validation with a clinical study. Rather, the methodology may provide a useful framework for identifying patterns, subgroups, and evidence gaps that warrant further investigation.

Our work has limitations inherent to the use of real-world data, similar to other studies [12,34]. First, the Flatiron Health database, while regarded as a comprehensive data source, relies on electronic health records originally collected for the purpose of patient care rather than research. As a result, the dataset may contain errors or missing information that could influence our results. For instance, variables such as ECOG performance status and genetic biomarkers may be incomplete due to workflows in clinical practice, patients leaving the care system, or missed follow-ups. Second, TTNT in real-world data is limited by missing data and non-disease-related factors. Because it relies on administrative records, treatment changes due to toxicity, insurance barriers, or patient preference may be misclassified as disease progression. TTNT may also be incompletely captured when patients receive care outside the network. Third, as these data reflect U.S. clinical practice and healthcare delivery, the findings may not be generalizable to populations, healthcare systems, or care settings outside the United States. Nevertheless, a strength of our framework is that it is flexible, meaning that it can be trained in a straightforward manner with patient data from other geographic regions or healthcare settings. Leveraging real-world data for OncoITE is aligned with calls for high-quality “real-world evidence” to optimize treatment use [35]. Unlike randomized trials in oncology, which often apply extensive eligibility restrictions [17–20], our cohort is drawn from routine clinical practice and therefore captures a comparatively broader patient population, which may help generate insights for groups that are underrepresented in trials. Nevertheless, as with other conclusions derived from any real-world data, prospective randomized controlled trials are ultimately necessary to validate our findings with regard to efficacy and safety.

Beyond data quality, our conclusions rest on assumptions that are standard in causal inference from observational data but cannot be fully verified. Counterfactual outcomes are never observed directly, and their estimation relies on the assumptions of no unmeasured confounding, sufficient overlap (positivity) between treatment groups, and consistency of the observed and potential outcomes. We mitigated overlap violations through a propensity-based reliability constraint, but residual confounding from unmeasured factors cannot be excluded. Moreover, the reported policy gains are model-based, in-sample plug-in estimates: although we computed them from out-of-fold predictions to limit optimism, they may still overstate the benefit achievable in practice and do not represent observed clinical outcomes. These considerations reinforce that the results are hypothesis-generating and require prospective validation.

The treatment definition lacked sufficient granularity to capture potential heterogeneity in treatment patterns. Targeted therapies were deliberately aggregated into a single treatment class (TARG) to ensure adequate sample size and statistical power for individualized effect estimation across all five first-line strategies. This aggregation combines agents with distinct molecular indications and mechanisms of action (e.g., EGFR, ALK, ROS1, and BRAF inhibitors), which may obscure mutation-specific effects and limit clinical interpretability. Consequently, a predicted benefit for the targeted-therapy class does not imply benefit from any specific targeted agent, and our findings should not be read as support for targeted therapy in patients who lack an approved actionable alteration. Analyses at the level of individual agents would require substantially larger mutation-specific subcohorts and are an important direction for future work.

Further, we prioritized TTNT as the primary endpoint, which allows to capture the time during which the cancer remains stable before new treatments become necessary. This choice is clinically motivated as it aligns with the goal of supporting treatment decisions by identifying when intervention is needed due to disease progression. However, other endpoints, such as OS, are also of interest, but which can also be seamlessly analyzed by our framework (see our analysis in Supplementary Figures S3 and following). In addition, our framework operates at the level of treatment strategies rather than individual drugs, which is motivated by clinical considerations in that the choice of the optimal treatment strategy is challenging and in that clinical evidence is subject to gaps [8]. While the effectiveness of treatment strategies can vary due to differences in dosage and schedules, these parameters often follow established guidelines involving patient-specific factors. Given that we use comprehensive information about demographic, clinical, pathological, and genomic factors, it is likely that these variations are appropriately accounted for in our framework. Furthermore, research exists to optimize treatment parameters such as dosage [36, 37], but which is complementary to our framework.

In sum, our results demonstrate how ML can be used to predict personalized treatment outcomes in cancer patients, which can help to analyze treatment effect heterogeneity and identify potential predictive biomarkers. Crucially, our framework is general and can be applied across different cancer types, patient populations, lines of treatment, and clinical endpoints. By generating hypotheses about relative treatment effectiveness, candidate predictive biomarkers, and clinically relevant patient subgroups, OncoITE may help prioritize future validation studies and support the generation of real-world evidence for precision oncology.

## 4 Methods

### 4.1 Cohort description

#### Data source

This study utilized the nationwide, deidentified U.S.-based Flatiron Health-Foundation Medicine NSCLC clinicogenomic database (FH-FMI CGDB). This database comprises data from approximately 280 U.S. cancer clinics (approximately 800 sites of care) and is subject to measures designed to protect patient confidentiality and prevent reidentification. Retrospective longitudinal clinical data were derived from electronic health records (EHRs) and included both structured and unstructured patient-level information, curated through technology-enabled abstraction. These data were deterministically linked, in a deidentified manner, to genomic data generated from Foundation Medicine comprehensive genomic profiling (CGP) assays [34]. Genomic alterations were identified using FoundationOne® next-generation sequencing (NGS)-based CGP assays covering more than 300 cancer-related genes [38, 39].

The Flatiron Health database is considered a leading real-world research database in oncology due to the rigorous data curation and abstraction processes as well as extensive validations. In particular, prior validation analyses compared the Flatiron mortality data against the gold-standard National Death Index, finding large agreement [40].

#### Inclusion and exclusion criteria

Our study cohort was derived from FH-FMI CGDB and consisted of adults (≥ 18 years) with a diagnosis of NSCLC between January 1, 2013, and September 9, 2020 who had linked comprehensive genomic profiling results. Inclusion criteria were as follows: (1) a diagnosis of advanced or metastatic NSCLC, defined as stage IIIB, IIIC, IVA, or IVB disease, or an initial diagnosis of early-stage NSCLC with subsequent disease recurrence or progression; (2) at least one recorded line of therapy administered in the advanced or metastatic setting; (3) receipt of a first-line treatment that fell within one of the treatment strategies of interest (i.e., CHEMO, CHEMO+IMMU, CHEMO+TARG, IMMU, or TARG). We excluded patients with an Eastern Cooperative Oncology Group (ECOG) performance status greater than 1 (on a 5-point scale, where higher scores indicate greater disability), patients with overall survival longer than the 95th percentile of observed survivals (to limit the influence of extreme outliers), and patients who did not receive one of the pre-specified first-line therapies. The restriction to ECOG 0–1 was included to improve comparability of treatment groups and limit confounding due to performance status, as patients with poorer performance status are less likely to be eligible for, or able to switch between, the full set of treatment strategies considered here. We note, however, that this restriction narrows the analysis cohort relative to the broader real-world population and may limit generalizability to patients with ECOG ≥ 2, who are frequently encountered in routine clinical practice (Figure 2a). After applying these criteria, the final study cohort included *N* = 9, 812 patients.

#### Covariates

A high-dimensional set of patient-level features capturing demographic, clinical, pathological, and genomic characteristics was extracted and used as predictors in our framework (see Supplementary Table S1). Specifically, for each patient, we extracted demographic variables (age, sex, race/ethnicity), smoking history, ECOG performance status, disease stage, laboratory values (complete blood count, metabolic panel, liver function tests), pathological biomarkers (PD-L1 expression, tumor mutational burden, microsatellite instability status, and genomic alterations such as EGFR, ALK, ROS1, KRAS, and BRAF), and metastatic spread across 18 anatomical sites. For all covariates that may vary over time such as the laboratory values, we used the last measured value before the observed treatment assignment. Patient characteristics at baseline are summarized in Table 1.

### 4.2 Treatment and outcome definitions

We defined five treatment groups: (1) chemotherapy (CHEMO), (2) immunotherapy (IMMU), (3) chemotherapy and immunotherapy (CHEMO+IMMU), (4) targeted therapy (TARG), and (5) chemotherapy and targeted therapy (CHEMO+TARG). Our primary clinical endpoint was TTNT, or time in days until initiation of subsequent treatment or death, whichever occurred first. We performed additional analyses using OS, or time in days from treatment initiation until death (see supplementary materials). Further, we compared the OncoITE-selected treatment strategies using both endpoints by agreement and Cohen’s kappa. Both endpoints were modeled as time-to-event outcomes, with censoring handled for patients without events during follow-up.

### 4.3 Data preprocessing

#### Feature representation

We assembled a baseline covariate matrix comprising demographic and clinical characteristics, tumor biomarkers, laboratory measurements, and metastatic-site indicators (see Supplementary Table S1). Categorical covariates were one-hot encoded. Non-numeric columns that remained after encoding (excluding patient identifiers) were removed to ensure a purely numeric design matrix.

#### Missingness handling and normalization

Missing values are common in real-world clinicogenomic data because electronic health records are collected for clinical care rather than research. Restricting the analysis to patients with complete covariates (complete-case analysis) would have substantially reduced the sample size and could have resulted in selection bias [41]. To retain a larger and more representative cohort, we therefore harmonized missingness indicators by mapping sentinel values (e.g., `NA` strings and `-1` codes) to missing values and imputed missing continuous covariates using their median. Median imputation is a simple and widely used strategy that preserves cohort size; it is a single, unconditional imputation and, as such, does not by itself recover the full conditional distribution of the missing values and understates imputation uncertainty. An equivalent way to encode the same information is to retain the imputed value together with a binary missing-value indicator per covariate [41]. We regard median imputation as adequate for the hypothesis-generating aims of this work, while noting that its assumptions may not hold for all covariates and that more elaborate procedures (e.g., multiple imputation) could be used in confirmatory follow-up analyses. To reduce sensitivity to extreme values in routinely collected clinical measures, continuous covariates were winsorized by clipping to the 1st and 99th percentiles and then standardized to zero mean and unit variance. These transformations were applied exclusively to baseline covariates and did not use outcome information.

#### Leakage prevention and excluded variables

We removed administrative variables and treatment/process-related fields (e.g., identifiers, line metadata, dates, and treatment-duration variables) prior to model training to avoid inadvertent leakage of post-treatment information into baseline predictors.

### 4.4 OncoITE framework

#### 4.4.1 Modeling approach

We developed a state-of-the-art framework from the field of causal ML [4, 35] to predict how anticancer interventions affect patient outcomes while controlling for a high-dimensional set of potentially confounding variables. The primary goal of OncoITE is to predict the ITE, that is, patient-specific differences in expected outcomes under alternative treatment strategies. The ITE is a causal estimand and thus requires a causal approach rather than purely predictive ML [4], because predictive ML models capture associations in the data but do not capture cause-effect relationships, that is, how differences in patient outcome are influenced by treatments. In contrast, causal ML explicitly targets treatment effects and enables counterfactual reasoning [4,35], allowing clinicians to ask how outcomes for a given patient would change if a different treatment were administered.

Methodologically, OncoITE predicts patient outcomes based on a method inspired by the so-called T-learner [24]; that is, OncoITE fits a different random survival forest [23] for each treatment group, which then allows to compare the predicted outcomes to obtain ITEs. The OncoITE architecture based on the T-learner offers several advantages that are particularly relevant in the clinical context of aNSCLC. (i) The T-learner approach naturally accommodates high-dimensional, real-world patient data to make covariate-adjusted predictions. Unlike joint modeling approaches such as the S-learner [24], it mitigates treatment regularization bias where the treatment variable is regularized in the presence of a high-dimensional input space and where clinically relevant treatment effect heterogeneity is thus lost [42]. (ii) The T-learner naturally supports settings with more than two treatment options (unlike other methods such as the causal survival forests [43]), which is essential in aNSCLC where patients are often eligible for multiple competing strategies, including chemotherapy, immunotherapy, targeted therapy, and combination regimens. Modeling each treatment arm independently further helps in addressing imbalances across observed treatment frequencies, which could otherwise lead to estimation issues in jointly trained models. To further support reliable estimation in the presence of treatment imbalances and limited overlap between treatment arms [44], OncoITE estimates propensity scores using additional random forest models to characterize the observed treatment assignment policy and restricts inference to regions with sufficient empirical support. (iii) The T-learner approach naturally learns complex, nonlinear heterogeneity in survival predictions across treatments, thereby capturing how different therapies interact with patient-specific demographic, clinical, pathological, and genomic characteristics, and which thus enables the estimation of ITEs.

Existing approaches from causal ML are limited in the ability to address one (or multiple) requirements (i)–(ii) from above. On the one hand, traditional predictive ML models do not estimate counterfactuals or treatment effects and therefore cannot support treatment comparisons or counterfactual decision-making [45]. Similarly, traditional Cox regression cannot deal with high-dimensional data. Many existing causal ML methods [24, 46] can estimate treatment effects, but are designed for traditional outcomes, and not for time-to-event data as in survival analysis. Further, existing causal ML methods for survival analysis [47, 48] are limited to estimating treatment effects as differences of expected or restricted mean survival times of mostly binary treatment comparisons, but cannot be extended to predict full counterfactual survival curves of multi-treatment oncology data. OncoITE addresses these limitations and provides a unified framework for predicting ITEs in complex oncology settings with survival data.

##### Notation

Let *X* denote baseline covariates, *A* ∈ {1, 2*,…,n_A_*} the observed treatment strategies (e.g., CHEMO), and (*T,* Δ) the observed time-to-event outcome and event indicator. Our goal was to estimate treatment-specific counterfactual survival functions

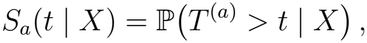

where *T* ^(^*^a^*^)^ denotes the potential event time under treatment *a*. Right-censoring implies that only (*T,* Δ) are observed, while *T* ^(^*^a^*^)^ is not directly observed for all *a*.

##### Multi-arm T-learner with survival outcomes

We used a T-learner architecture [24] for multi-treatment effect heterogeneity: we trained a separate survival model for each treatment strategy *a* using only patients who received *A* = *a*. This yields treatment-specific estimators of the conditional survival function 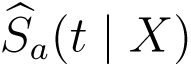 for all *a* ∈ {1*,…,n_A_*}.

##### Random survival forests

For each treatment arm, we fit a random survival forest (RSF) [23] to model right-censored outcomes without imposing parametric assumptions on the hazard function. The use of random survival forests inside OncoITE provides additional advantages (e.g., over neural networks) due to their tree-based structure. In particular, such tree-based structure can effectively handle binary and categorical variables, such as genomic mutations (e.g., ALK, EGFR, ROS1, KRAS, BRAF), and generally offers robust performance in regions of limited overlap between treatment groups.

RSFs were configured with 500 trees, minimum node split size of 10, minimum leaf size of 15, and mtry = ⌊0.3*p*⌋ candidate features at each split (with *p* the number of baseline features).

##### Random forest propensity modeling and overlap constraint

To promote reliability under limited overlap, we estimated multi-class propensities 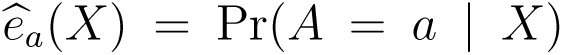 using a random forest classifier trained within each cross-validation fold and evaluated out-of-fold. Here, we leverage the same benefits of the tree-based structure as for the outcome prediction models.

Propensity scores were used in two ways. First, treatment selection was restricted to treatments with sufficient overlap, defined as 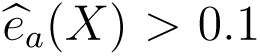 for a given patient. Second, counterfactual evaluation of patient–treatment predictions was restricted to patient–treatment pairs satisfying the same overlap threshold.

##### ITE prediction

For each patient and each treatment *a*, we summarized the OOF predicted survival function 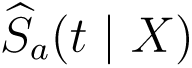 using the predicted median survival time 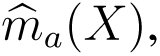 computed via linear interpolation at 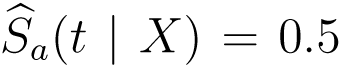 and right-censoring at the maximum modeled time if the curve did not cross 0.5. Based on these summaries, individualized treatment contrasts can be expressed as differences in predicted conditional medians, e.g.,

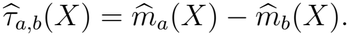

We then derive an individualized treatment policy *π*(*X*) ∈ {1*,…,n_A_*} that assigns treatment based on covariates *X* to maximize predicted clinical benefit under an overlap constraint.

##### Individualized treatment rule

The constrained policy was defined as

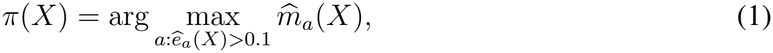

and was only assigned when at least one treatment satisfied the threshold.

#### 4.4.2 Training and evaluation pipeline

##### Out-of-fold counterfactual prediction

We evaluated all predictive and policy components using out-of-fold (OOF) predictions to limit overfitting-related optimism in the predicted survival functions. Specifically, we performed *K*-fold cross-validation with *K* = 2 folds using shuffled splits and a fixed random seed. In each fold, we trained treatment-specific RSFs on the training split and generated predicted survival functions for patients in the held-out split under each treatment model, producing OOF counterfactual survival estimates 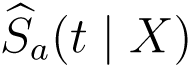 for every patient and treatment. In the same cross-validation procedure, we trained the multi-class propensity model on the training split and generated OOF propensity estimates 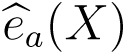 on the held-out split.

##### Common time grid

Because RSF predictions may be defined on fold- and arm-specific time grids, we interpolated predicted survival functions onto a common, treatment-specific time grid defined as the union of unique event times across folds for that treatment. This enabled consistent downstream summaries (e.g., median survival) and fair comparisons across treatments.

##### Discrimination and calibration metrics

Model performance was assessed within each observed treatment group using OOF predictions. We derived an OOF risk score as the negative area under the predicted survival curve, and evaluated discrimination using Harrell-style concordance

[49] for censored outcomes. Calibration-oriented accuracy was assessed using Brier scores at three prespecified reference time points (25th, 50th, and 75th percentiles of the treatment-specific time grid), and time-dependent discrimination was further summarized via cumulative/dynamic AUC at the same time points.

#### 4.4.3 Counterfactual evaluation of individualized treatment rule

##### Counterfactual evaluation

We conducted counterfactual evaluation which allows to simulate the outcomes under OncoITE-selected treatments versus those observed in the dataset [5]. We quantified individualized gain from the constrained policy relative to observed care using the OOF plug-in estimator

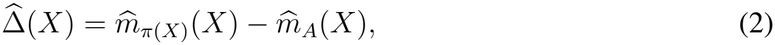

which compares the predicted median survival under the selected treatment to the predicted median survival under the treatment received. To compare predictions only where the highest-predicted treatment has sufficient empirical support, we restricted the patient-level comparisons (Figure 3 and Supplementary Figure S3) to patients whose highest-predicted treatment satisfied the overlap criterion, so that the propensity constraint does not alter the selected treatment. At the population level, we constructed policy-specific survival curves by averaging patient-level OOF survival functions under (i) observed treatments and (ii) OncoITE-selected treatments.

##### Statistical testing

To test whether the treatments improved predicted outcomes within observed-treatment strata in our simulation, we performed one-sided paired Wilcoxon signed-rank tests comparing the OncoITE-selected-policy predicted medians to the received-treatment predicted medians (alternative: selected *>* received). We report the paired effect size and corresponding *p*-values.

##### Statistical analysis

Group comparisons used nonparametric tests (one-sided Wilcoxon signed-rank tests for paired within-patient comparisons and one-sided Mann–Whitney *U* tests for independent groups), as indicated in the respective figures. Reported *p*-values are descriptive and were not adjusted for multiple comparisons; accordingly, the subgroup- and biomarker-level findings are interpreted as exploratory and hypothesis-generating rather than as confirmatory statistical evidence.

##### Uncertainty quantification

We quantified uncertainty in descriptive survival comparisons between observed treatment groups using Kaplan–Meier estimators with confidence intervals. For model-based policy curves, we aggregated patient-level predicted survival functions under each policy and visualized between-patient variability as pointwise bands of ±1 standard deviation of the corresponding predicted survival probabilities (i.e., ± sd*_i_*(*Ŝ*_*π*(*Xi*)_(*t* | *X_i_*)) for the policy curve).

#### 4.4.4 Validation and robustness

##### Model validation

Model validation and comparison are often challenging in causal ML [4, 35]. A common heuristic for performance assessment is to report the prediction performance on factual data, that is, whether the patient outcomes are correctly predicted for the given treatments in the dataset. This allows to study whether the model is generally suitable to capture the underlying data-generating process. Here, we find that the prediction is overall good (Supplementary Table S3).

##### Robustness checks

Further, we followed established best practices for causal ML with observational time-to-event data [4, 35, 50] to probe the robustness of the OncoITE-selected treatment strategies. First, we assessed robustness to limited overlap in real-world treatment assignment by comparing an unconstrained policy to a propensity-constrained policy that only selects treatments with sufficient empirical support for a given patient. Further, we examined statistical robustness of the inferred policy benefit using paired, within-stratum nonparametric testing (Wilcoxon signed-rank) comparing predicted outcomes under the OncoITE-selected treatment versus the received treatment, and visualized uncertainty in aggregated policy survival curves using variability bands derived from patient-level predicted survival functions.

Because individualized treatment selection may be unreliable for patients with limited empirical support for specific treatments, we compared (i) an *unconstrained* policy that selects the treatment with the highest predicted median outcome and (ii) a *constrained* policy that only selects treatments with estimated propensity 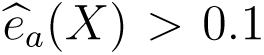 and then selects the best among feasible arms. We report the resulting selection coverage (fraction of patients for whom at least one feasible arm exists) and evaluate the constrained policy using OOF predictions. We applied this overlap-constrained policy evaluation under both endpoint choices (TTNT and OS) to ensure that conclusions about benefit were not driven by extrapolation outside regions of common support. In addition, to mitigate instability in low-support treatment arms during cross-validation, treatment-specific survival models were only fit within a fold if the fold contained at least 10 patients receiving that treatment.

As an additional robustness check, we explored an alternative instantiation of OncoITE using neural network-based survival models [51] in place of random survival forests. In our evaluation, this approach yielded unstable training and less well-calibrated survival predictions, particularly in regions with sparse covariate overlap. Further, this approach could not model heterogeneity between observations in one treatment arm when incorporating high-dimensional features such as the genomic biomarkers, which are predominantly binary variables. This limitation is consistent with the fact that tree-based models, such as random survival forests, in comparison to neural networks, naturally accommodate sparse and binary predictors such as genomic markers through recursive splitting. Consequently, we focused on random survival forests as the primary modeling strategy inside OncoITE.

##### Results for OS endpoint

To demonstrate the generalizability for alternative endpoints, we repeated the complete modeling, prediction, and counterfactual evaluation pipeline using OS as the time-to-event endpoint (Supplementary Figures S2–S7). Concretely, we refit all treatment-specific RSFs under the OS endpoint, recomputed out-of-fold (OOF) counterfactual survival functions *Ŝ*_*a*_^OS^(*t* | *X*) for all treatments, and derived an OS-optimized policy by maximizing the predicted median OS for each patient. Again, the overall model fit was good (Supplementary Table S4). We then re-evaluated (i) the distribution of individualized policy gains relative to observed care under the OS-based utility and (ii) population-level policy survival curves under OS. In addition, we quantified the extent to which the choice of endpoint changes individualized treatment selection by cross-tabulating each patient’s OncoITE-selected treatment under TTNT versus OS (Supplementary Table S5) and summarizing agreement beyond chance using Cohen’s kappa.

#### 4.4.5 Implementation

We implemented the entire analysis in Python using `scikit-survival (version 0.23.1)` for survival modeling, `scikit-learn (version 1.5.2)` for preprocessing, and `matplotlib (version 3.9.2)` and `seaborn (version 0.13.2)` for visualization. Hyperparameters for the random survival forests and the propensity score random forest were tuned via an iterative, analyst-guided procedure, prioritizing strong factual predictive performance on the prespecified discrimination and calibration metrics while verifying that the models learned meaningful covariate-conditional heterogeneity within treatment arms. In particular, we adjusted mtry to maintain stable factual performance while improving the sensitivity of *Ŝ*_*a*_(*t* | *X*) to variation in *X*. We automated data cleaning, model training, cross-validation, and results generation to minimize manual errors and ensure reproducibility. All analysis scripts are available from the authors upon request.

## Ethics statement

No ethical approval was necessary at the host institution (Ludwig-Maximilians-Universität München, LMU Munich School of Management) due to the de-identified, non-interventional design of the study.

## Data availability

The data that support the findings of this study were originated by and are the property of Flatiron Health, Inc. and Foundation Medicine, Inc., which has restrictions prohibiting the authors from making the data set publicly available. Requests for data sharing by license or by permission for the specific purpose of replicating results in this manuscript can be submitted to.

## Code availability

The code for our OncoITE framework is available from the authors upon request.

## Acknowledgments

This work has been supported by the German Federal Ministry of Research, Technology and Space (Grant: 03MT4W04B).

## Author contributions

J.S., T.P., and S.F. designed the study. J.S., D.F., and S.F. developed the methodological framework. J.S. implemented the framework and conducted data analysis. J.S. and O.-A.C. generated the visualizations. O.D. provided clinical interpretations. J.S., O.-A.C., and S.F. drafted the manuscript. All authors reviewed and approved the manuscript.

## A Supplementary Tables

**Table S1:**
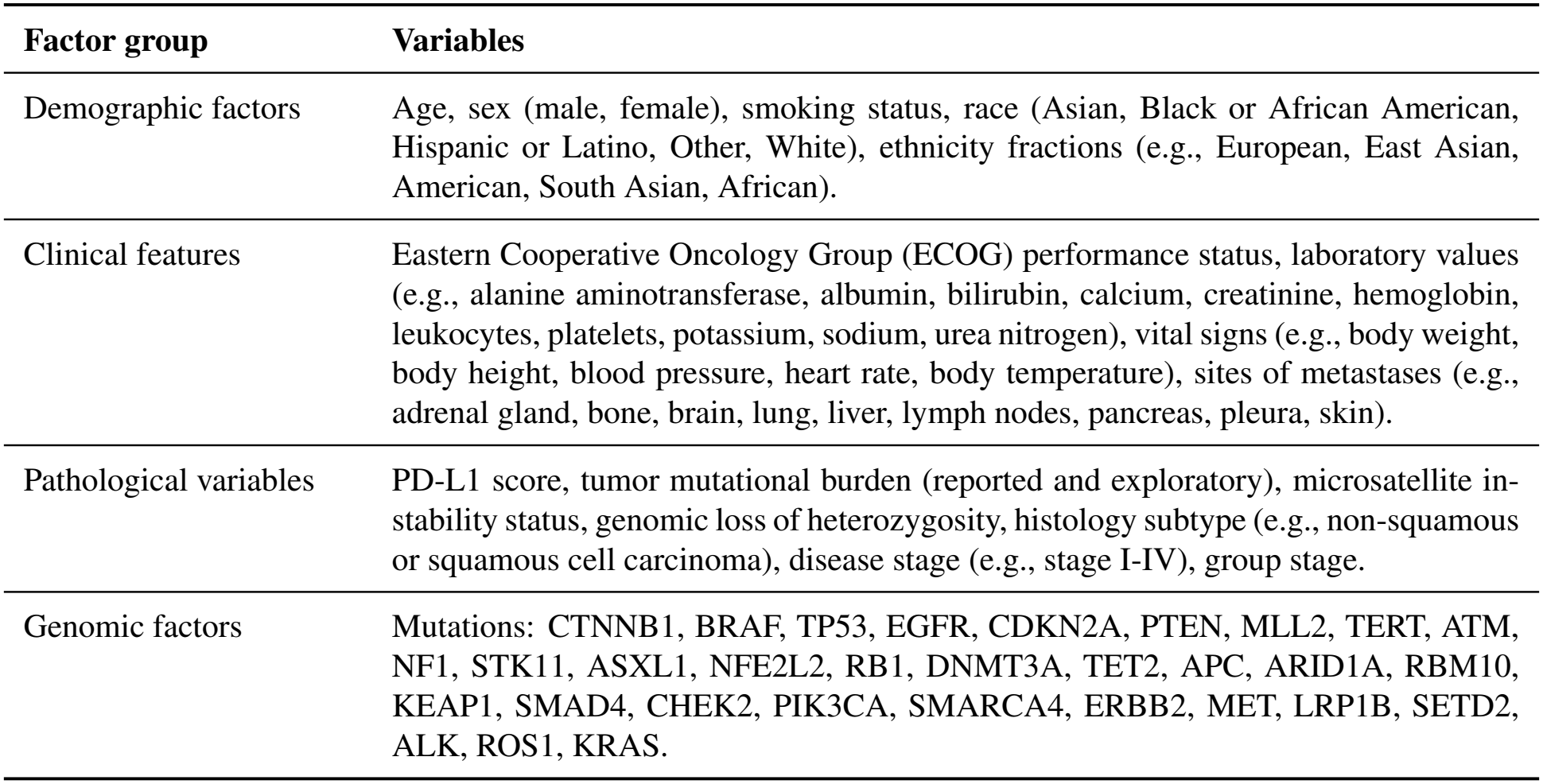
Overview of patient- and disease-related factors used in our analysis. Factors (i.e., demographic, clinical, pathological, genomic) are listed with their individual variables, and were used as input features for the ML models. Genomic factors were filtered for the most frequent mutations in the data.

**Table S2:** OncoITE-selected vs. observed treatment usage (TTNT as endpoint).

| Treatment | OncoITE-selected (%) | Observed (%) | Difference (pp) |
|---|---|---|---|
| CHEMO | 12.21 | 36.57 | −24.36 |
| IMMU | 20.72 | 17.36 | 3.36 |
| CHEMO+IMMU | 34.38 | 23.05 | 11.32 |
| TARG | 25.64 | 13.42 | 12.22 |
| CHEMO+TARG | 7.05 | 9.60 | −2.55 |

**Table S3:**
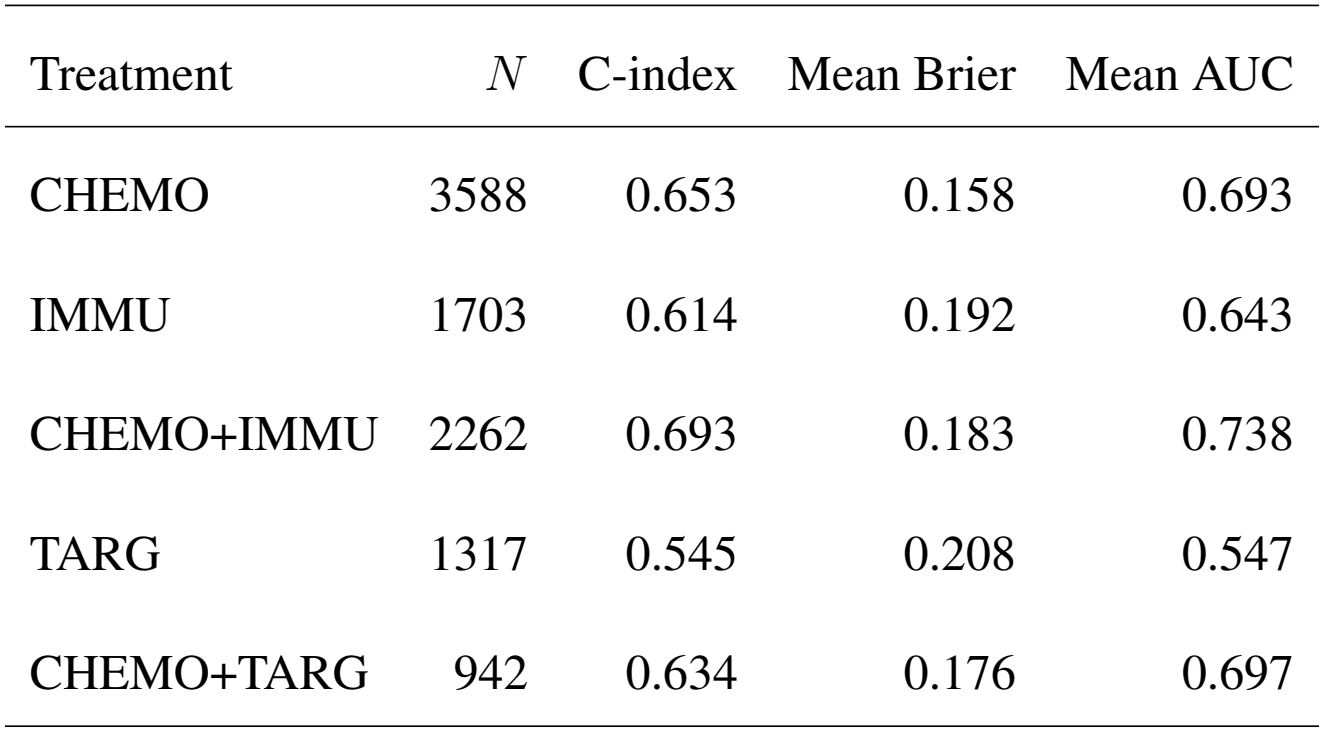
Cross-validated factual model performance by treatment arm (TTNT as endpoint). We evaluated each treatment-specific random survival forest on the subset of patients who actually received that treatment strategy (factual evaluation). All metrics were computed from cross-validation out-of-fold predictions such that each patient’s predicted survival function was produced by a model trained without that patient, reducing optimism bias and matching the causal use case where model-derived counterfactual predictions are subsequently used for policy evaluation. Reported metrics are Harrell-style C-index (discrimination; 0.5 indicates chance, higher is better), mean Brier score averaged across prespecified evaluation time points (overall prediction error/calibration under censoring; lower is better), and mean time-dependent AUC averaged across the same time points (time-dependent discrimination; higher is better). Across arms, discrimination was generally above chance and consistent with useful prognostic signal in a heterogeneous, censored real-world oncology setting: C-indices ranged from 0.545 to 0.693 and mean AUCs from 0.547 to 0.738, with strongest performance for CHEMO+IMMU (C-index = 0.693, mean AUC = 0.738) followed by CHEMO (0.653, 0.693) and CHEMO+TARG (0.634, 0.697), and intermediate performance for IMMU (0.614, 0.643). The TARG arm showed lower but still slightly above-chance discrimination (C-index = 0.545, mean AUC = 0.547), which might also result from stronger overlap violations due to the treatment guidelines; correspondingly, it had the highest mean Brier score (0.208), whereas CHEMO had the lowest (0.158). Sample size *N* denotes the number of patients in the corresponding observed treatment group.

| Treatment | *N* | C-index | Mean Brier | Mean AUC |
|---|---|---|---|---|
| CHEMO | 3588 | 0.653 | 0.158 | 0.693 |
| IMMU | 1703 | 0.614 | 0.192 | 0.643 |
| CHEMO+IMMU | 2262 | 0.693 | 0.183 | 0.738 |
| TARG | 1317 | 0.545 | 0.208 | 0.547 |
| CHEMO+TARG | 942 | 0.634 | 0.176 | 0.697 |

**Table S4:** Cross-validated factual model performance using OS as endpoint. Same evaluation protocol as Supplementary Table S3 but with OS as the time-to-event endpoint. Relative to TTNT-based evaluation, discrimination was consistently higher across arms (C-index range: 0.629–0.711; mean AUC range: 0.673–0.751), with strongest performance again for CHEMO+IMMU (C-index = 0.711, mean AUC = 0.751). Mean Brier scores were in a narrow range (0.191–0.201), indicating broadly comparable overall prediction error across treatment arms under the OS endpoint.

| Treatment | *N* | C-index | Mean Brier | Mean AUC |
|---|---|---|---|---|
| CHEMO | 3588 | 0.675 | 0.194 | 0.706 |
| IMMU | 1703 | 0.663 | 0.199 | 0.702 |
| CHEMO+IMMU | 2262 | 0.711 | 0.191 | 0.751 |
| TARG | 1317 | 0.641 | 0.201 | 0.690 |
| CHEMO+TARG | 942 | 0.629 | 0.200 | 0.673 |

**Table S5:** Agreement between endpoint-specific individualized treatment selections. Contingency table comparing each patient’s OncoITE-selected treatment when the policy is derived from predicted median OS (rows) versus predicted median TTNT (columns). Diagonal cells indicate agreement between endpoints; off-diagonal cells indicate that the preferred treatment changes when switching the optimization target from TTNT to OS. Overall agreement beyond chance was moderate (Cohen’s *κ* = 0.43, SE = 0.005), which is plausible in this setting because OS is influenced not only by first-line treatment benefit but also by post-assignment factors (e.g., subsequent therapy lines, treatment modifications, and external influences) that are not fully characterized at baseline. Agreement was high for targeted therapy alone (TARG), where most patients OncoITE-selected for TARG under OS were also selected for TARG under TTNT (2103 patients), and for CHEMO+IMMU (971 patients). For CHEMO and CHEMO+TARG, selections more frequently differed across endpoints, reflecting that optimizing TTNT versus OS can lead to different trade-offs in individualized ranking without implying that either policy is uniformly superior; accordingly, we report both endpoint-specific policies and interpret selections in the context of the intended clinical objective.

|  | OncoITE-selected under TTNT |  |  |  |  |
| OncoITE-selected under OS | CHEMO | CHEMO+IMMU | CHEMO+TARG | IMMU | TARG |
|---|---|---|---|---|---|
| CHEMO | 1084 | 1300 | 14 | 1231 | 238 |
| CHEMO+IMMU | 32 | 971 | 0 | 9 | 0 |
| CHEMO+TARG | 60 | 940 | 678 | 470 | 174 |
| IMMU | 18 | 47 | 0 | 317 | 1 |
| TARG | 4 | 115 | 0 | 6 | 2103 |

## B Supplementary Figures

**Figure S1:**
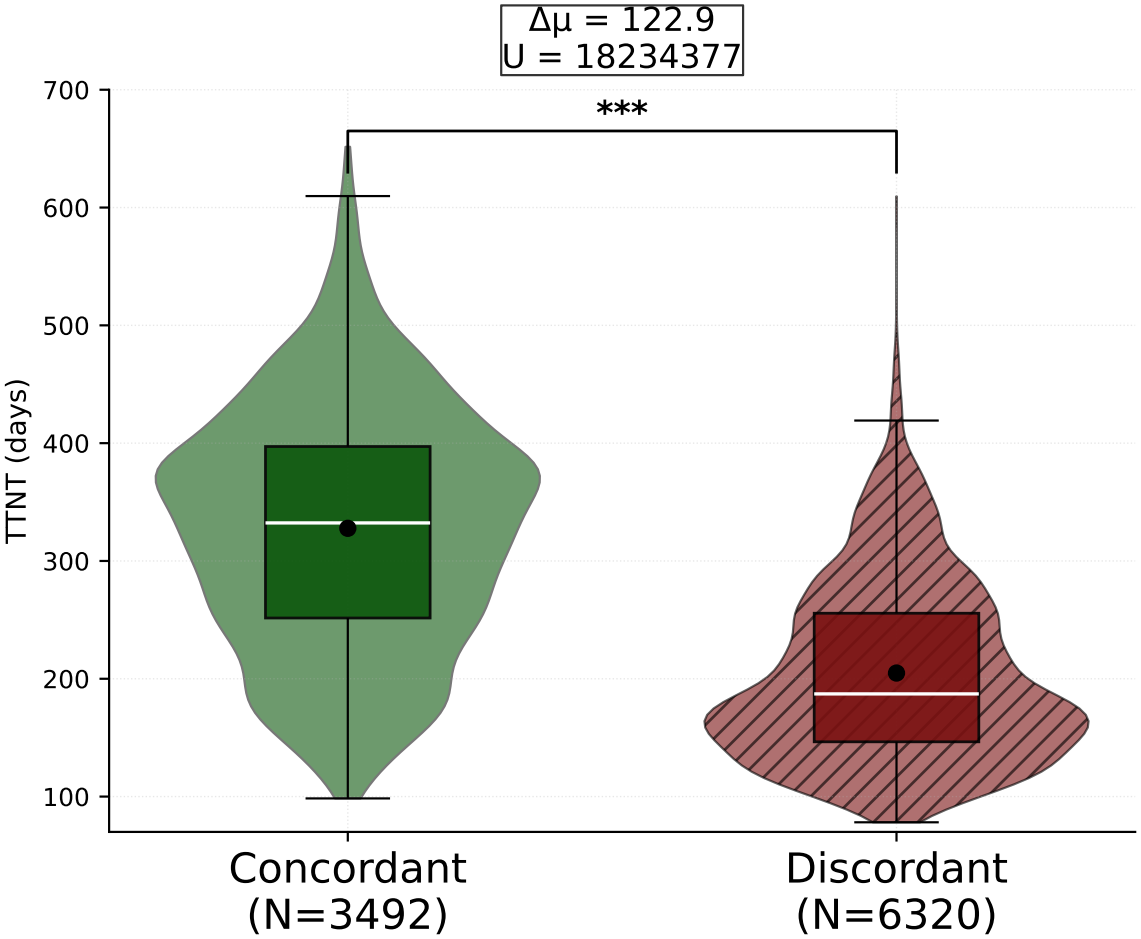
Predicted outcomes under observed treatment stratified by policy concordance in aNSCLC patients. Violin plots compare the distribution of predicted time-to-next-treatment (TTNT) under the actually received (observed) treatment between *concordant* patients (for whom the OncoITE-selected treatment matches the received treatment) and *discordant* patients (for whom the OncoITE-selected treatment differs from the received treatment). Boxplots indicate the median and interquartile range, with whiskers extending to 1.5×IQR, with mean values shown as points. Medians were *x̃*_conc_ =332.3 days and *x̃*_disc_ =187.2 days (difference in medians 145.1 days, difference in means Δ*µ* 122.9 days). Statistical comparison was performed using a one-sided Mann–Whitney *U* test for independent samples, testing whether TTNT in the concordant group was greater than TTNT in the discordant group (*p <* 0.001).

**Figure S2:**
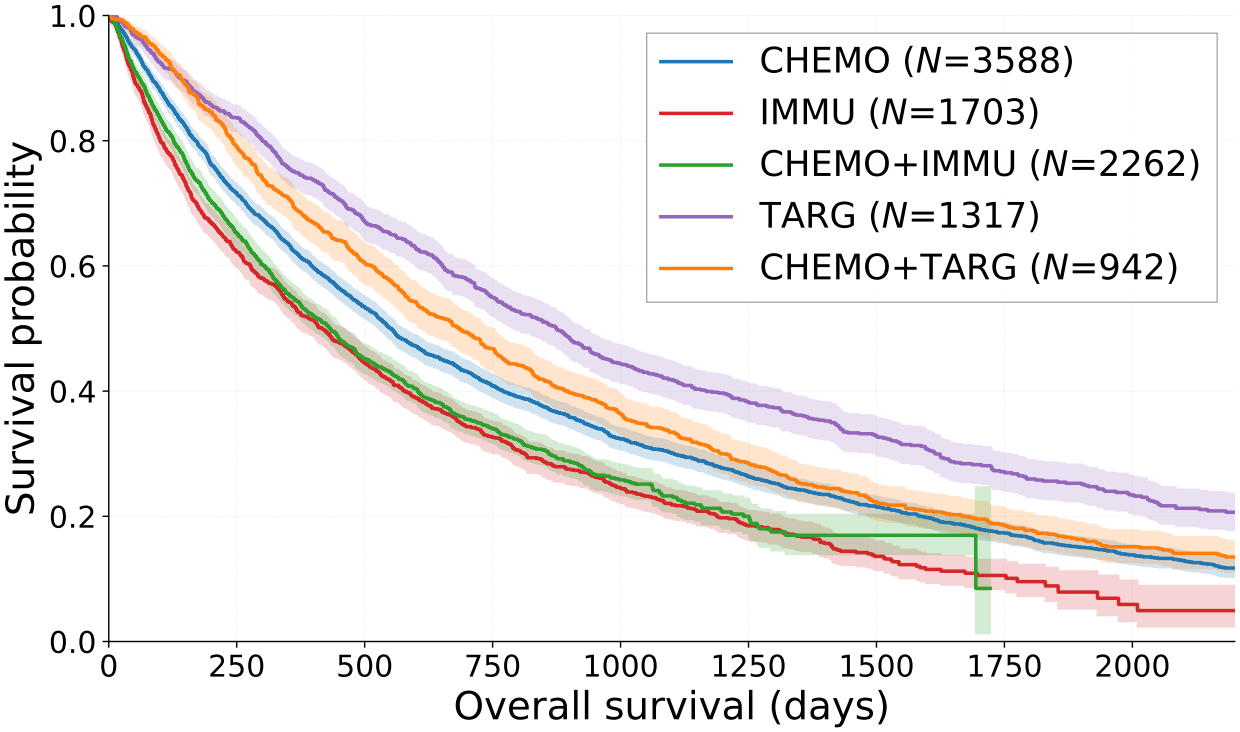
Kaplan-Meier curves for overall survival. The analysis is based on all patients receiving first-line of treatment (*N* = 9, 812).

**Figure S3:**
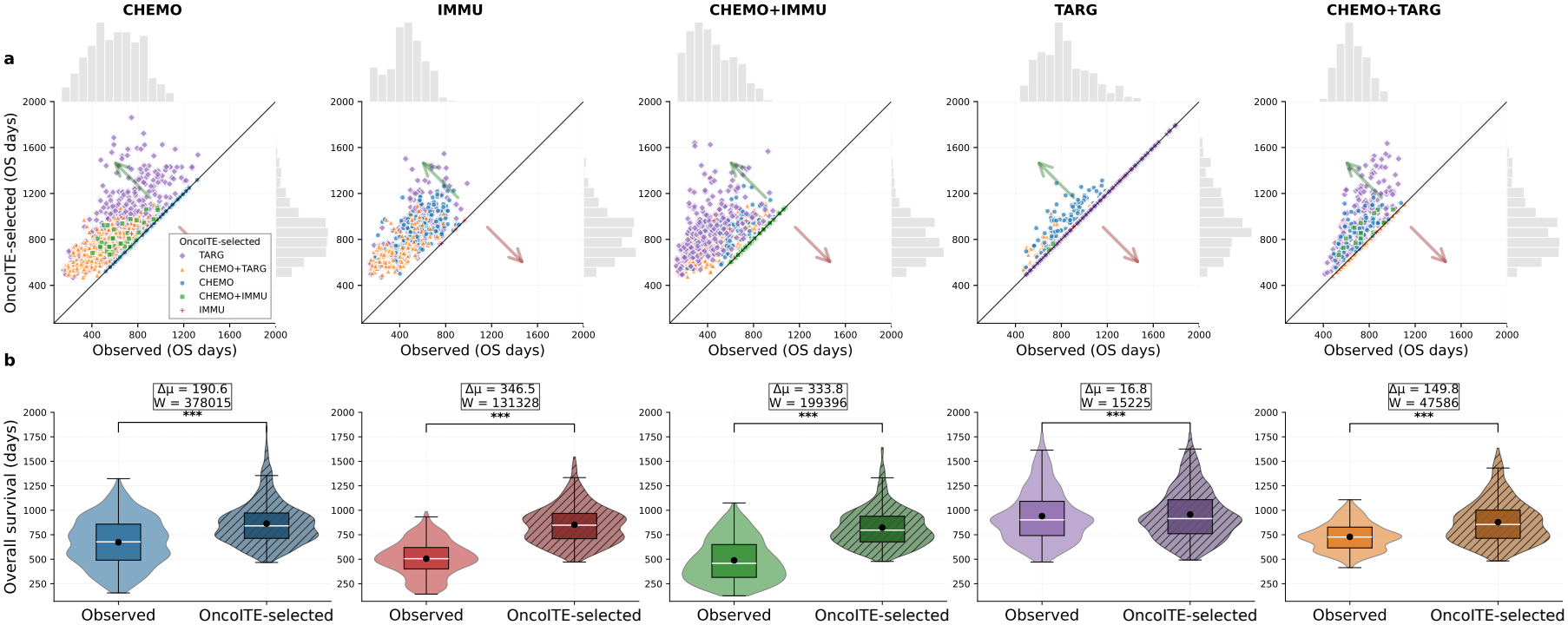
Comparison of observed and OncoITE-selected treatments in aNSCLC patients for OS as an alternative endpoint. **a**, Scatter plots show the predicted outcome (OS) under observed versus OncoITE-selected treatment. Each of the five scatterplots displays the subset of patients that have actually received the respective first-line treatment. Each point represents an individual patient, with marker color/shape indicating the treatment selected by OncoITE. The diagonal line denotes parity (i.e., no difference between observed and OncoITE-selected treatment), while points above the line indicate potential improvement with the OncoITE-selected treatment. **b**, Violin plots show the predicted outcome distribution under observed versus OncoITE-selected treatment within each treatment subgroup. Statistical comparisons were performed using a one-sided Wilcoxon signed-rank test for paired samples, testing whether the median within-subject difference in predicted OS (i.e., predicted under the OncoITE-selected treatment minus predicted under the received treatment) was greater than zero. Statistical significance is indicated by asterisks (*^∗^p <* 0.05, *^∗∗^p <* 0.01, *^∗∗∗^p <* 0.001). Overall, we observe similar trends in OncoITE-selected policies and predicted treatment benefit between TTNT and OS as endpoints. Also with respect to overall survival, the population treated with TARG was expected to have the lowest benefit from the OncoITE-selected policy compared to the populations treated with the other treatments.

**Figure S4:**
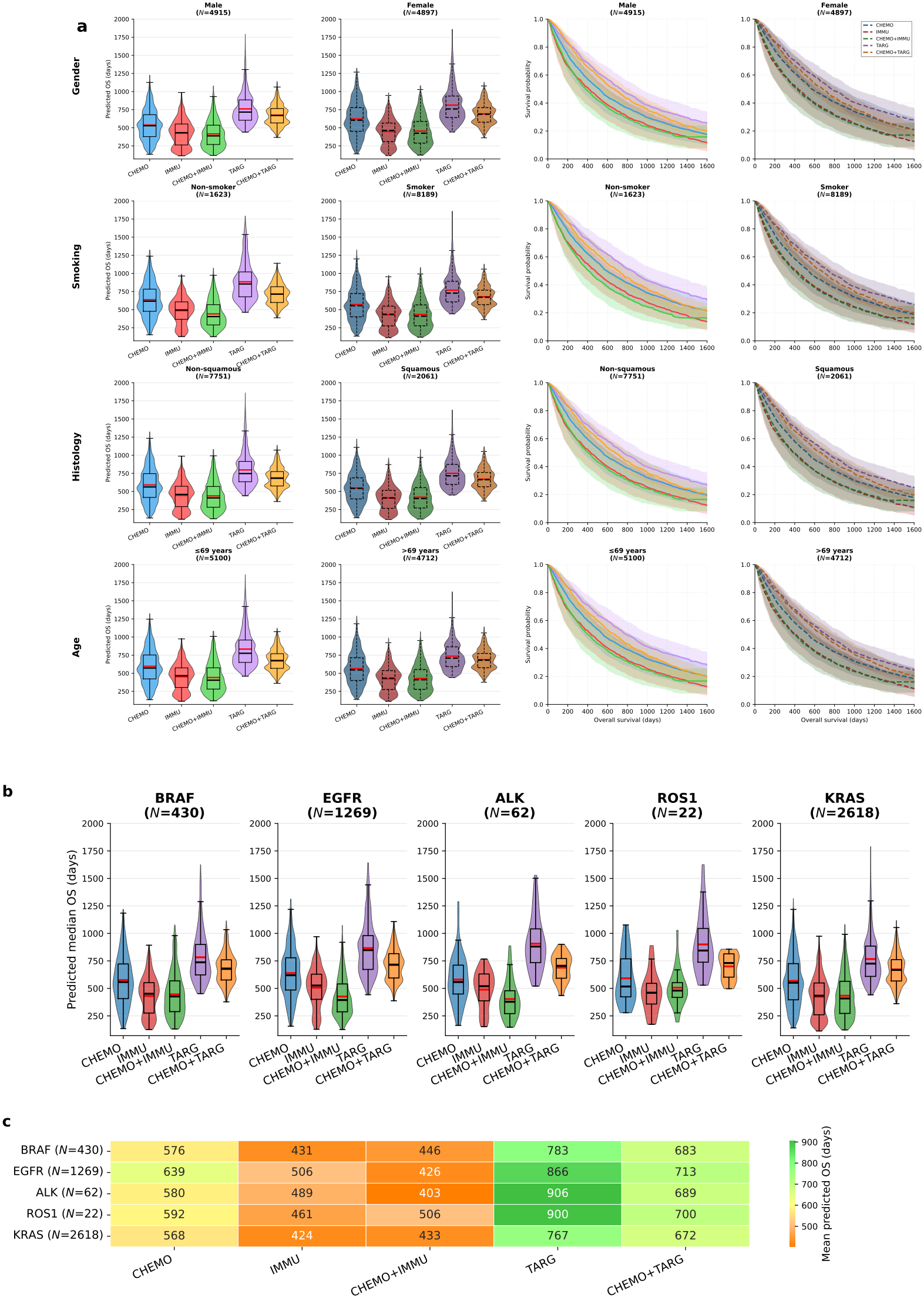
Subgroup analysis across demographic and genomic factors for OS as an alternative endpoint. Analysis of OncoITE-selected treatments stratified by key demographic (age, sex, smoking status) and genomic subgroups (BRAF, EGFR, ALK, ROS1, KRAS). **a**, Violin plots show the distribution of predicted OS (in days) across treatment strategies and demographic/clinical subgroups. **b**, Violin plots show the distribution of predicted OS (in days) across treatment strategies and biomarker subgroups. **c**, The heatmap displays the mean predicted OS for all subgroup-treatment combinations, highlighting distinct response patterns. Overall, we observe similar trends in OncoITE-selected policies and predicted treatment benefit between TTNT and OS as endpoints, especially with respect to predicted benefit for the different genetic biomarkers.

**Figure S5:**
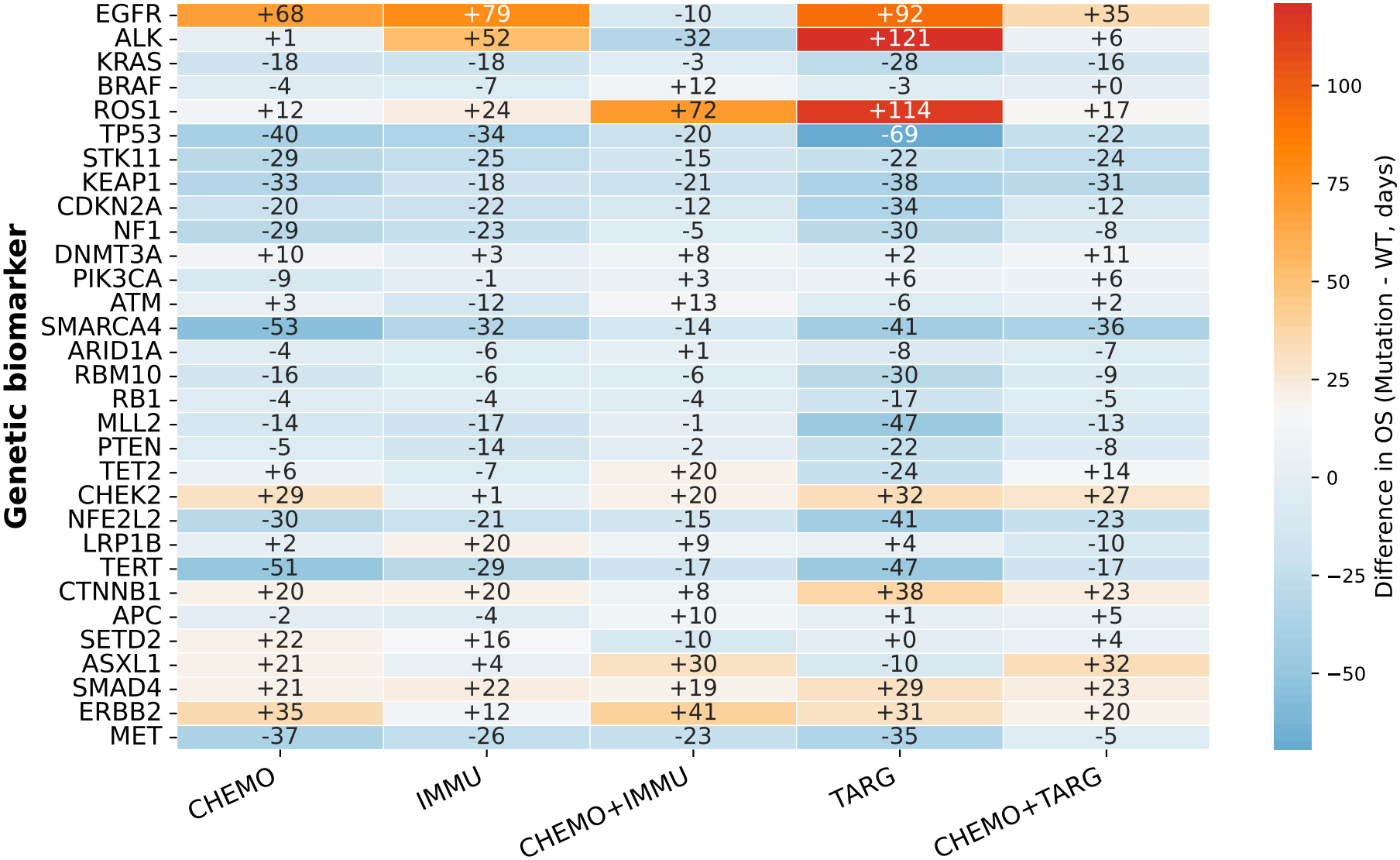
Predictive genomic biomarkers of treatment-specific benefit for OS as an alternative endpoint. Heatmap shows the difference in mean predicted OS (mutation minus wild-type [WT], in days) for all 31 genomic biomarkers used as model inputs (Supplementary Table S1) across treatment strategies. Positive values (red) indicate better outcomes among patients having the mutation compared to wild-type, while negative values (blue) indicate worse outcomes. Overall, we observe similar trends in OncoITE-selected policies and predicted treatment benefit between TTNT and OS as endpoints, especially with respect to predicted benefit for the different genetic biomarkers.

**Figure S6:**
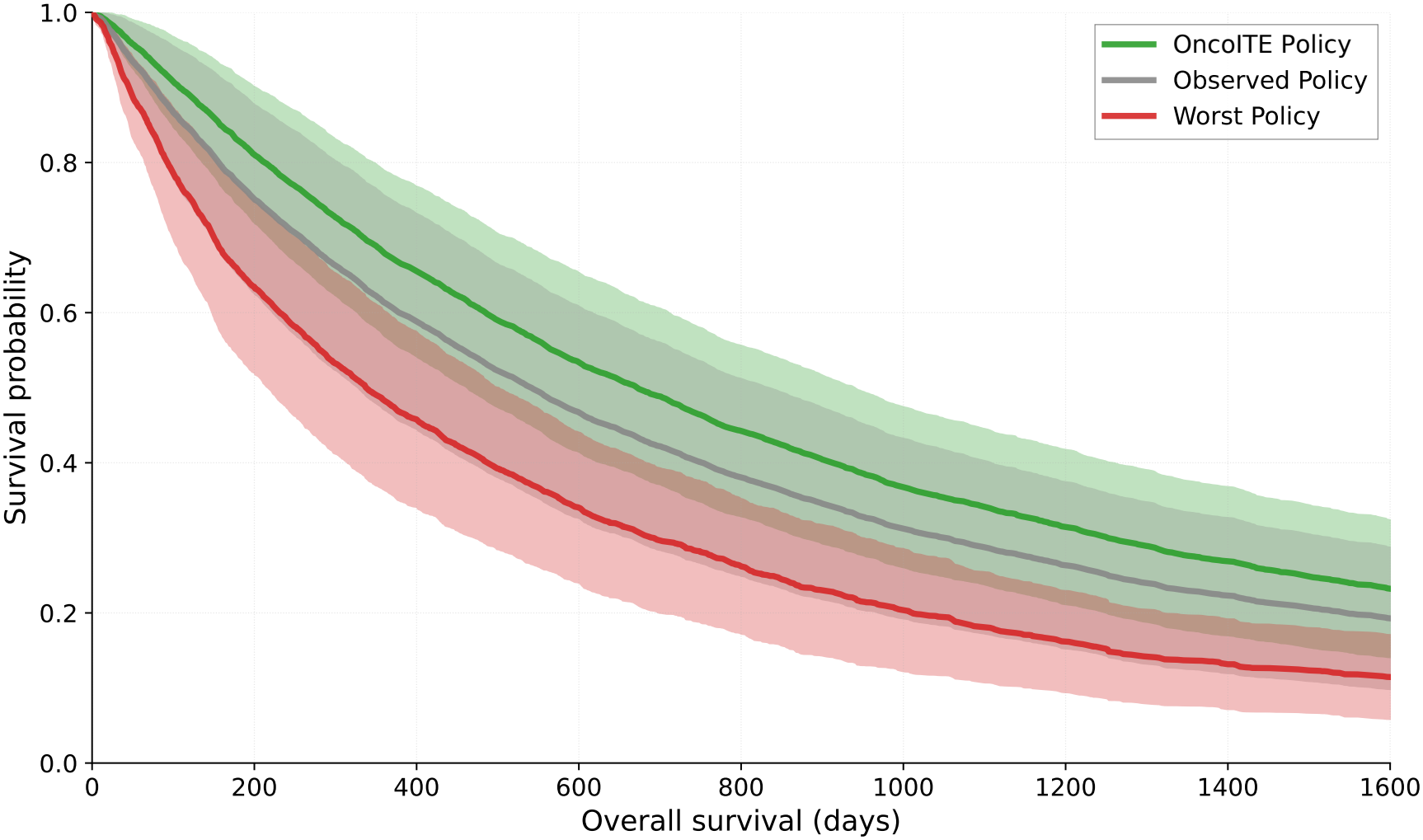
Counterfactual evaluation of OncoITE-selected treatment strategies for OS as an alternative endpoint. Curves showing population-level survival under three treatment policies: the OncoITE-selected (green), observed (gray), and worst predicted (red) strategies. The OncoITE-selected curve represents the counterfactual scenario in which each patient receives the treatment with the highest predicted benefit from OncoITE, while the worst predicted curve reflects assignment to the least beneficial treatment. Shaded regions indicate the pointwise mean ±1 standard deviation of the patient-level predicted survival probabilities, reflecting between-patient variability. Overall, we observe similar trends in OncoITE-selected policies and predicted treatment benefit between TTNT and OS as endpoints, with gains in predicted median overall survival of 130.4 days of the OncoITE-selected policy over the observed policy and of 334.3 days over the worst policy.

**Figure S7:**
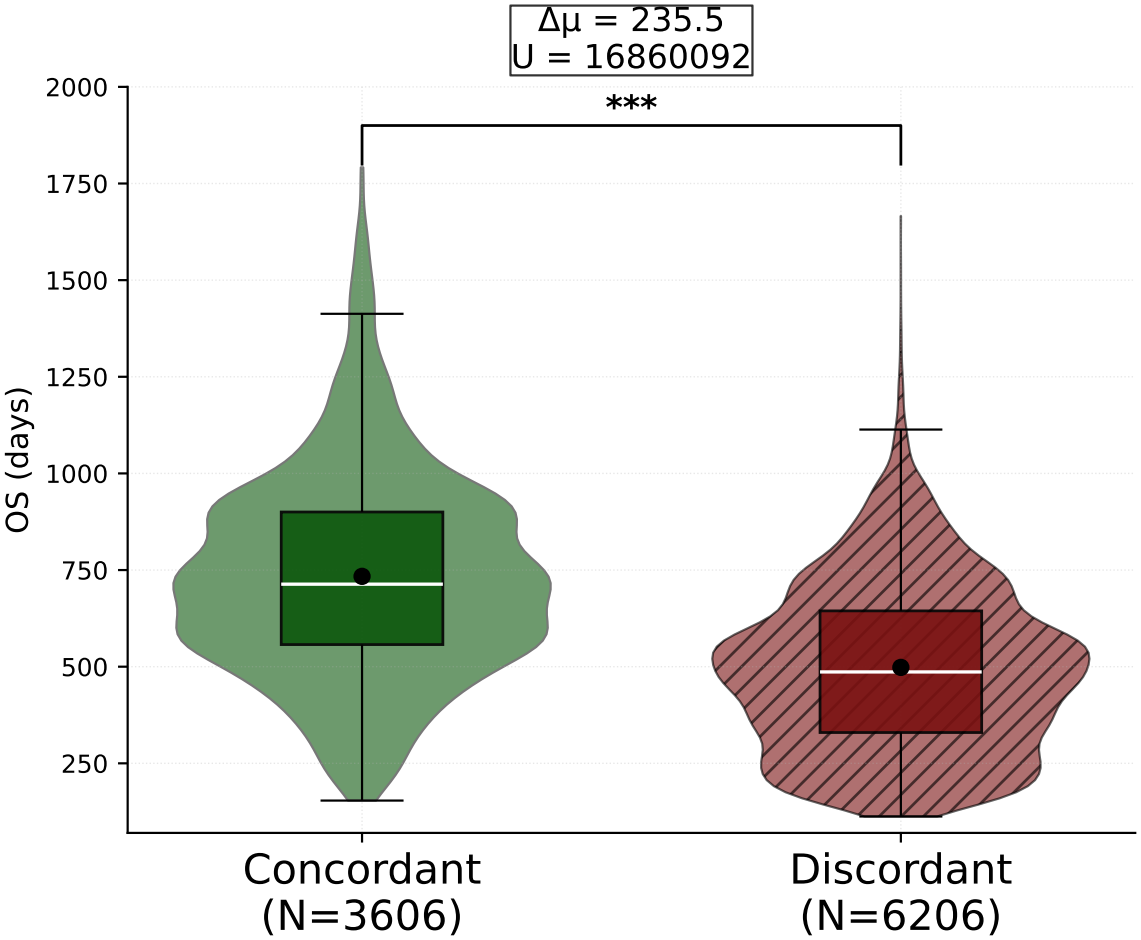
Predicted outcomes under observed treatment stratified by policy concordance in aNSCLC patients for OS as an alternative endpoint. Violin plots compare the distribution of predicted overall survival under the actually received (observed) treatment between *concordant* patients (for whom the OncoITE-selected treatment matches the received treatment) and *discordant* patients (for whom the OncoITE-selected treatment differs from the received treatment). Boxplots indicate the median and interquartile range, with whiskers extending to 1.5×IQR, with mean values shown as points. Medians were *x̃*_conc_ =713.5 days and *x̃*_disc_ =486.4 days. Statistical comparison was performed using a one-sided Mann–Whitney *U* test for independent samples, testing whether predicted overall survival in the concordant group was greater than in the discordant group.

## References

[1] Perez-Lopez, R., Ghaffari Laleh, N., Mahmood, F. & Kather, J. N. A guide to artificial intelligence for cancer researchers. Nature Reviews Cancer 24, 427–441 (2024).

[2] Placido, D. et al. A deep learning algorithm to predict risk of pancreatic cancer from disease trajectories. Nature Medicine 29, 1113–1122 (2023).

[3] Haue, A. D., Hjaltelin, J. X., Holm, P. C., Placido, D. et al. Artificial intelligence-aided data mining of medical records for cancer detection and screening. The Lancet Oncology 25, e694–e703 (2024).

[4] Feuerriegel, S. et al. Causal machine learning for predicting treatment outcomes. Nature Medicine 30, 958–968 (2024).

[5] Desai, R. J., et al. Individualized treatment effect prediction with machine learning - salient considerations. NEJM Evidence 3, EVIDoa2300041 (2024).

[6] Schröder, M. et al. Causal machine learning in personalized medicine: A scoping review. The Lancet Digital Health (2026). In press.

[7] Surveillance Research Program, National Cancer Institute. SEER*Explorer: An interactive website for SEER cancer statistics [Internet]. Data source(s): SEER Incidence Data, November 2023 Submission (1975-2021), SEER 22 registries (excluding Illinois and Massachusetts). Expected Survival Life Tables by Socio-Economic Standards. (2024). URL https://seer.cancer.gov/statistics-network/explorer/. Version: Nov 5, 2024.

[8] Planchard, D. et al. Metastatic non-small cell lung cancer: ESMO Clinical Practice Guidelines for diagnosis, treatment and follow-up. Annals of Oncology 29, iv192–iv237 (2018).

[9] Soria, J.-C. et al. Osimertinib in untreated EGFR-mutated advanced non–small-cell lung cancer. New England Journal of Medicine 378, 113–125 (2018).

[10] Abernethy, A. P. et al. Real-world first-line treatment and overall survival in non-small cell lung cancer without known EGFR mutations or ALK rearrangements in US community oncology setting. PLOS ONE 12, e0178420 (2017).

[11] Brahmer, J. et al. Nivolumab versus docetaxel in advanced squamous-cell non–small-cell lung cancer. New England Journal of Medicine 373, 123–135 (2015).

[12] Khozin, S. et al. Real-world progression, treatment, and survival outcomes during rapid adoption of immunotherapy for advanced non-small cell lung cancer. Cancer 125, 4019– 4032 (2019).

[13] Mateo, J. et al. Delivering precision oncology to patients with cancer. Nature Medicine 28, 658–665 (2022).

[14] Shrager, J. & Tenenbaum, J. M. Rapid learning for precision oncology. Nature Reviews Clinical Oncology 11, 109–118 (2014).

[15] Booth, C. M., Karim, S. & Mackillop, W. J. Real-world data: Towards achieving the achievable in cancer care. Nature Reviews Clinical Oncology 16, 312–325 (2019).

[16] Tonelli, M. R. & Shirts, B. H. Knowledge for precision medicine: Mechanistic reasoning and methodological pluralism. JAMA 318, 1649–1650 (2017).

[17] Liu, R. et al. Evaluating eligibility criteria of oncology trials using real-world data and ai. Nature 592, 629–633 (2021).

[18] Fehrenbacher, L., Ackerson, L. & Somkin, C. Randomized clinical trial eligibility rates for chemotherapy (CT) and antiangiogenic therapy (AAT) in a population-based cohort of newly diagnosed non-small cell lung cancer (NSCLC) patients. Journal of Clinical Oncology 27, 6538–6538 (2009).

[19] Kim, E. S. et al. Broadening eligibility criteria to make clinical trials more representative: American Society of Clinical Oncology and Friends of Cancer Research Joint Research State-ment. Journal of Clinical Oncology 35, 3737–3744 (2017).

[20] Unger, J. M., Vaidya, R., Hershman, D. L., Minasian, L. M. & Fleury, M. E. Systematic review and meta-analysis of the magnitude of structural, clinical, and physician and patient barriers to cancer clinical trial participation. JNCI: Journal of the National Cancer Institute 111, 245–255 (2019).

[21] Angus, D. C. & Chang, C.-C. H. Heterogeneity of treatment effect: Estimating how the effects of interventions vary across individuals. JAMA 326, 2312–2313 (2021).

[22] Segal, J. B. et al. Assessing heterogeneity of treatment effect in real-world data. Annals of Internal Medicine 176, 536–544 (2023).

[23] Ishwaran, H., Kogalur, U. B., Blackstone, E. H. & Lauer, M. S. Random survival forests. The Annals of Applied Statistics 2, 841–860 (2008).

[24] Künzel, S. R., Sekhon, J. S., Bickel, P. J. & Yu, B. Metalearners for estimating heterogeneous treatment effects using machine learning. Proceedings of the National Academy of Sciences (PNAS) 116, 4156–4165 (2019).

[25] Li, Y. et al. Real-world management of patients with epidermal growth factor receptor (EGFR) mutation-positive non–small-cell lung cancer in the USA. PLOS ONE 14, e0209709 (2019).

[26] Skoulidis, F. et al. STK11/LKB1 mutations and PD-1 inhibitor resistance in KRAS-mutant lung adenocarcinoma. Cancer Discovery 8, 822–835 (2018).

[27] Meyer, M.-L. et al. New promises and challenges in the treatment of advanced non-small-cell lung cancer. The Lancet 404, 803–822 (2024).

[28] Sullivan, R. J. & Weber, J. S. Immune-related toxicities of checkpoint inhibitors: mechanisms and mitigation strategies. Nature reviews Drug discovery 21, 495–508 (2022).

[29] Mok, T. S. et al. Gefitinib or carboplatin–paclitaxel in pulmonary adenocarcinoma. New England Journal of Medicine 361, 947–957 (2009).

[30] Shaw, A. T. et al. Crizotinib versus chemotherapy in advanced alk-positive lung cancer. New England Journal of Medicine 368, 2385–2394 (2013).

[31] Ohnmacht, A. J. et al. The Oncology Biomarker Discovery framework reveals cetuximab and bevacizumab response patterns in metastatic colorectal cancer. Nature Communications 14, 5391 (2023).

[32] Shalit, U., Johansson, F. D. & Sontag, D. Estimating individual treatment effect: generalization bounds and algorithms. In International Conference on Machine Learning, 3076–3085 (2017).

[33] Pearl, J. Causality (Cambridge University Press, 2009).

[34] Singal, G. et al. Association of patient characteristics and tumor genomics with clinical outcomes among patients with non-small cell lung cancer using a clinicogenomic database. JAMA 321, 1391–1399 (2019).

[35] Dang, L. E. et al. A causal roadmap for generating high-quality real-world evidence. Journal of Clinical and Translational Science 7, E212 (2023).

[36] Schweisthal, J., Frauen, D., Melnychuk, V. & Feuerriegel, S. Reliable off-policy learning for dosage combinations. Advances in Neural Information Processing Systems (NeurIPS) 36 (2024).

[37] Schwab, P., Linhardt, L., Bauer, S., Buhmann, J. M. & Karlen, W. Learning counterfactual representations for estimating individual dose-response curves. In Proceedings of the AAAI Conference on Artificial Intelligence, 5612–5619 (2020).

[38] Frampton, G. M. et al. Development and validation of a clinical cancer genomic profiling test based on massively parallel dna sequencing. Nature biotechnology 31, 1023–1031 (2013).

[39] Woodhouse, R. et al. Clinical and analytical validation of foundationone liquid cdx, a novel 324-gene cfdna-based comprehensive genomic profiling assay for cancers of solid tumor origin. PloS one 15, e0237802 (2020).

[40] Zhang, Q., Gossai, A., Monroe, S., Nussbaum, N. C. & Parrinello, C. M. Validation analysis of a composite real-world mortality endpoint for patients with cancer in the United States. Health Services Research 56, 1281–1287 (2021).

[41] Little, R. J. A. & Rubin, D. B. Statistical Analysis with Missing Data (John Wiley & Sons, Hoboken, NJ, 2019), 3rd edn.

[42] Chernozhukov, V. et al. Double/debiased machine learning for treatment and causal parameters. The Econometrics Journal 21, 1–68 (2018).

[43] Cui, Y., Kosorok, M. R., Sverdrup, E., Wager, S. & Zhu, R. Estimating heterogeneous treatment effects with right-censored data via causal survival forests. Journal of the Royal Statistical Society Series B: Statistical Methodology 85, 179–211 (2023).

[44] D’Amour, A., Ding, P., Feller, A., Lei, L. & Sekhon, J. Overlap in observational studies with high-dimensional covariates. Journal of Econometrics 221, 644–654 (2021).

[45] Kern, C. et al. Algorithms for reliable decision-making need causal reasoning. Nature Computational Science 5, 356–360 (2025).

[46] Wager, S. & Athey, S. Estimation and inference of heterogeneous treatment effects using random forests. Journal of the American Statistical Association 113, 1228–1242 (2018).

[47] Hu, L., Ji, J. & Li, F. Estimating heterogeneous survival treatment effect in observational data using machine learning. Statistics in medicine 40, 4691–4713 (2021).

[48] Frauen, D., Schröder, M., Hess, K. & Feuerriegel, S. Orthogonal survival learners for estimating heterogeneous treatment effects from time-to-event data. Advances in Neural Information Processing Systems 38 (2025).

[49] Harrell Jr, F. E., Lee, K. L. & Mark, D. B. Multivariable prognostic models: issues in developing models, evaluating assumptions and adequacy, and measuring and reducing errors. Statistics in medicine 15, 361–387 (1996).

[50] Belthangady, C. et al. Causal deep learning reveals the comparative effectiveness of antihyperglycemic treatments in poorly controlled diabetes. Nature Communications 13, 6921 (2022).

[51] Curth, A., Lee, C. & van der Schaar, M. Survite: Learning heterogeneous treatment effects from time-to-event data. Advances in Neural Information Processing Systems 34, 26740– 26753 (2021).

